# HemoPrint: a method for immune system monitoring from a small volume of capillary blood

**DOI:** 10.64898/2026.12.17.26368558

**Authors:** Elena Ramos Varas, Amber Van Daele, Hanne Van Droogenbroeck, Koen Kas, Stijn Lambrecht, Pieter Mestdagh, Jo Vandesompele

## Abstract

Whole-blood transcriptomics captures dynamic changes in immune and physiological state, but its use for frequent, longitudinal monitoring is limited by venipuncture, cold-chain logistics and the cost of library preparation. Here we present HemoPrint, an integrated workflow for whole-blood transcriptome profiling from 30-µL self-collected capillary microsamples. It combines volumetric absorptive microsampling on RNA stabilizer-treated tips with globin mRNA blocking and early-pooled 3′ end RNA library preparation. Stabilized microsamples can be kept at room temperature for one week and refrigerated for four weeks without compromising RNA quality, yielding reproducible transcriptomes that closely match those from venous blood (median within-donor r^2^ = 0.95). In an intra-day variation study, in which healthy volunteers collected eight microsamples at predefined time points throughout a single waking period, inter-individual differences dominated the transcriptome, while time of day and meals produced smaller but consistent shifts in inflammatory, neutrophil, and erythroid programs. In a study with microsamples from leukopenic and non-leukopenic patients, HemoPrint recovered the expected loss of neutrophil-derived transcripts, confirming that clinically relevant changes in blood composition are captured. HemoPrint thus provides a practical basis for scalable, self-collected longitudinal transcriptomic studies.

## Introduction

Whole-blood transcriptomics provides a dynamic view of human physiology by capturing changes in gene expression associated with immune activity, disease, environmental exposures, and therapeutic interventions. Unlike relatively stable molecular features, the blood transcriptome can change rapidly in response to physiological and pathological stimuli, making it particularly attractive for monitoring health over time [1–6]. Despite this potential, conventional venous blood collection and processing challenge the application of transcriptomics to frequent and longitudinal monitoring [7,8]. Venipuncture requires trained personnel and relatively large blood volumes, making repeated sampling burdensome, and restricting collection to specific locations and time points. Furthermore, RNA expression levels are particularly sensitive to pre-analytical conditions: delays between blood collection and downstream processing, as well as differences in storage temperature and sample handling, can alter measured gene expression profiles [9,10].

Blood microsampling offers an attractive alternative [11]. By collecting small volumes of capillary blood, microsampling reduces the burden associated with conventional venous collection and facilitates repeated and potentially decentralized sampling [11,12]. Dried blood spots (DBS) are among the most widely used microsampling approaches and have been applied in various biomedical contexts, including gene expression analysis and longitudinal studies [13–15]. Volumetric absorptive microsampling (VAMS) offers an alternative to conventional DBS. VAMS collects a defined blood volume onto an absorptive tip, reducing hematocrit-related sampling bias and simplifying sample processing [16,17]. VAMS may also facilitate self-collection, with higher usability scores reported than for DBS [18]. Although VAMS has been extensively explored for pharmacokinetic studies, therapeutic drug monitoring, and other bioanalytical applications [19], its application to whole-blood transcriptomics is less established.

In recent years, several approaches have been developed to combine blood self-collection with gene expression profiling, demonstrating the feasibility of decentralized and longitudinal transcriptomic studies [12,20–23]. However, these approaches generally rely on liquid blood collection and stabilization, which requires additional handling steps. Furthermore, conventional RNA-seq library preparation can be costly and labor-intensive, particularly when processing large numbers of samples. These considerations highlight the need for alternative workflows that combine minimally invasive blood collection, simplified sample handling, and cost-efficient transcriptomic profiling.

Here, we present HemoPrint, an integrated workflow for high-throughput, cost-efficient whole-blood transcriptome profiling from 30-µL VAMS capillary blood microsamples. The workflow encompasses sample collection, RNA stabilization, storage and transport, RNA extraction, globin mRNA blocking, early-pooling cDNA library preparation, sequencing, and downstream analysis. Beyond establishing the technical workflow, we evaluate its performance and its ability to capture biologically meaningful transcriptomic variation in different scenarios. First, we assess RNA stability during storage and determine the conditions under which microsamples yield accurate RNA sequencing data. Next, we determine the analytical limit of quantification of the complete workflow. We then compare transcriptomic profiles from capillary microsamples and conventional venous blood, followed by an intra-day study to characterize inter-individual and intra-individual blood transcriptome variation. Finally, we evaluate the workflow using samples from individuals with leukopenia, a clinically relevant setting in which expected changes in blood cell composition can be assessed. Together, these experiments demonstrate HemoPrint’s potential for scalable and longitudinal (self-collected) whole-blood transcriptome profiling in research and clinically relevant settings.

## Materials and methods

### Ethical approval

Sample collection was approved by the Ethics Committee of UZ Ghent University Hospital (Ghent, Belgium). The storage-condition, limit-of-quantification, capillary-versus-venous and intra-day studies were approved under reference BC-00422, and all volunteers in these studies provided written informed consent before sample collection. The leukopenia study was approved under reference ONZ-2025-0153 and used residual blood collected during routine clinical analysis in accordance with the Belgian Law of 19 December 2008 on human body material.

### Storage conditions

To optimize storage conditions, blood was drawn from a single individual into a VACUETTE Z No Additive tube (Greiner Bio-One). 96 microsamples were prepared by immediately dipping the tips of Mitra VAMS (Trajan, Torrance, CA, USA) devices into the blood. To test how an RNA stabilizer affects RNA quality, half of the VAMS tips were pre-treated with an RNA stabilizer 24 hours before blood collection. Microsamples were stored at four temperatures (−20 °C, 4 °C, room temperature [22 °C] and 30 °C). RNA was isolated in triplicate once a week over four weeks (7, 14, 21, and 28 days) using the Maxwell RSC simplyRNA Blood Kit (Promega). RNA integrity was assessed with a Fragment Analyzer (Agilent).

RNA quality numbers (RQN) were analyzed to assess the effects of storage temperature (−20 °C, 4 °C, 22 °C and 30 °C), stabilizer pre-treatment (treated or untreated), and storage duration (7, 14, 21, and 28 days). A generalized least squares model was used to evaluate the effects of these factors and their interactions, accounting for differences in variability across temperatures. Pairwise comparisons with Holm correction were performed to assess the effect of pre-treatment under each storage condition and to compare storage temperatures against −20 °C in treated samples. Equivalence testing was performed using a margin of ±1.0 RQN. RNA degradation rates were estimated by treating storage duration as a continuous variable.

Sequencing libraries were prepared from 4 ng of input RNA using the QuantSeq Pool kit (Lexogen) with custom-developed globin mRNA blockers and sequenced on a NextSeq 2000 P2 flow cell (100 cycles) (Illumina).

Sequencing data were processed with Lexogen’s QuantSeq Pool analysis pipeline (https://github.com/Lexogen-Tools/quantseqpool_analysis). Briefly, reads were demultiplexed on the i1 barcode, and the 9-nt UMI was extracted and appended to the read name. Illumina adapter sequences and poly(A) tails were trimmed, short reads were removed, and each sample was downsampled to 2,000,000 reads. Reads were aligned to the human genome (GRCh38 primary assembly, Ensembl release 109 annotation) with STAR (v2.7.11b) [24] in single-end mode. BAM files were coordinate-sorted and indexed with SAMtools (v1.19.2) [25]. PCR duplicates were removed based on UMI sequence and alignment position using dedup from UMI-tools (v1.1.4) [26]. We used the default directional method, which allows up to one nucleotide mismatch between directly compared UMIs and uses read counts to determine whether to group them. The NH tag was used to select a representative read from each duplicate group, favouring reads with fewer reported alignments. Gene-level counts were obtained with featureCounts (Subread v2.0.6) [27] in forward-strand mode, counting only reads assigned unambiguously to a single locus.

Gene counts were analyzed in R (v4.4.2) with DESeq2 (v1.46.0) [28]. Only genes with at least 10 counts in at least 2 samples (the size of the smallest experimental group) were kept. Counts were normalized for library size and transformed with DESeq2’s variance-stabilizing transformation, so that a gene’s variance did not depend on its mean expression. Principal component analysis (PCA) was run on the variance-stabilized data with the RNAseqQC (v0.2.1) package. Samples were plotted on the first two principal components, colored by storage temperature and shaped by RNA-stabilizer pre-treatment.

For the gene-level comparison of storage conditions, the pre-treated microsample stored at 4 °C for 21 days that yielded no RNA was excluded, leaving 95 microsamples, and genes with fewer than 10 reads in total were removed, leaving 11,356 genes. A single DESeq2 model was fitted with one coefficient per combination of pre-treatment, storage temperature and storage duration (32 groups), so that dispersion estimates were shared across groups. Two sets of contrasts were tested with Wald tests. First, each storage condition was tested against microsamples of the same pre-treatment group stored for 7 days at −20 °C. Second, pre-treated microsamples were tested against untreated microsamples within each combination of temperature and duration. P-values were adjusted for multiple testing with the Benjamini–Hochberg procedure [29], and genes were called differentially expressed at FDR < 0.05. To compare expression profiles, the Pearson correlation coefficient (r) was computed across all 11,356 genes between every pair of microsamples, using variance-stabilized counts, and averaged over all sample pairs between the two conditions compared. The correlation between replicates within each −20 °C condition was computed in the same way, as the value expected for identically stored samples.

### The HemoPrint workflow

#### Blood microsampling and RNA stabilization

Capillary blood microsamples of 30 µL were collected with Mitra VAMS devices (Trajan, Torrance, CA, USA) following the manufacturer’s instructions. Before collection, the device tips were pre-treated with an RNA stabilizer; pre-treated tips retain their stabilizing capacity for up to two months (data not shown).

#### RNA extraction

Total RNA was isolated from whole-blood microsamples using the VAMNE Magnetic Cell/Tissue Total RNA Kit (RMA101-C2, Vazyme) with modifications. Each microsample tip was placed in a 2 mL tube (Eppendorf) to which 550 µL of pre-processing solution was added. Samples were vortexed for 10 s and incubated at room temperature for 10 min. To recover the lysate from the tip, samples were centrifuged at 16,900 × g for 5 min. Next, 500 µL of lysate was transferred to the binding plate. RNA binding, washing, DNase treatment and elution were then performed as part of the kit protocol, following the supplier’s recommendations. The eluate was then transferred to a well of a 96-well filter plate (Cytiva, #8034) for ultrafiltration, and the plate was centrifuged for 20 min at 1500 × g. To recover the concentrated RNA, 5.5 µL of water was added and mixed by pipetting, and 11.5 µL of the ultrafiltered RNA was transferred to a well of a new plate. RNA integrity was assessed with a Fragment Analyzer (Agilent), and RNA concentration was measured with a NanoDrop 1000 (Thermo Scientific).

#### cDNA library preparation with PRISMAseq

cDNA libraries were generated using the PRISMAseq protocol (Ramos, Van Droogenbroeck et al., in preparation) with a few modifications. Briefly, up to 100 ng of whole-blood RNA from each microsample was incubated with a mix of three locked nucleic acid (LNA)-based oligonucleotides targeting hemoglobin transcripts (*HBB*, *HBA1,* and *HBA2*) and a sample-specific barcoded oligo-dT primer. Reverse transcription (RT) was initiated by adding an RT mix to obtain 10 mM DTT, 0.5 mM dNTPs, 200 U ProtoScript RT (New England Biolabs), 1× ProtoScript RT buffer and 8 U RNaseOUT (Invitrogen) in a final reaction volume of 20 µL. Reactions were incubated for 60 min at 42 °C, followed by enzyme inactivation for 20 min at 65 °C.

Twenty-four finished RT reactions were combined and concentrated using 30-kDa Amicon Ultra centrifugal filters (0.5 mL; Millipore), and the concentrate volume was purified with AMPure XP beads (0.8 beads:volume ratio). Residual RT primers were removed by treatment with thermolabile Exonuclease I (New England Biolabs) following the manufacturer’s instructions, followed by an additional bead cleanup. After second-strand cDNA synthesis with tailed random primers and Klenow exo– and a bead cleanup, a qPCR assay was performed to determine the number of library amplification cycles using 10% of the purified cDNA. The remaining 90% of the purified cDNA was amplified using three fewer cycles than the qPCR-derived value with PrimeTime Gene Expression Master Mix and 250 nM of each i5 and i7 index primer. A final bead cleanup was performed, and libraries were eluted in 14 µL nuclease-free water. Library quality was assessed on a Fragment Analyzer (Agilent). Final libraries were quantified with Qubit dsDNA HS assay kit (Invitrogen, Q33231) and pooled in equimolar amounts for sequencing.

#### Sequencing data processing

Sequencing reads were processed through a common pipeline, run per sample as independent jobs on an HPC cluster, with quality-control and quantification steps run once all per-sample processing had completed.

Each sequencing run yielded one provided FASTQ read pair (R1, R2) per pooled RNA sample ID, already separated by a single i5/i7 index combination. Reads were demultiplexed to individual, sample-level FASTQ files using idemux (v0.1.6).

Read 2 of each demultiplexed sample carried a 9-nucleotide unique molecular identifier (UMI) at its 5′ end, which was extracted and appended to the read name using UMI-tools (v1.1.4) extract. Read 1, the biologically informative cDNA read, was then trimmed with cutadapt (v4.9) [30] in two chained passes: first removing residual Illumina adapter sequence (minimum overlap 20 bp, quality cutoff Q20), then trimming poly(A) tails (a run of 18 As); reads shorter than 15 bp after trimming were discarded at each pass. Only read 1 was carried forward to alignment; read 2 served solely as the source of the UMI. Read quality was additionally monitored with FastQC (v0.11.9) after demultiplexing, UMI extraction, adapter trimming and, where applicable, subsampling.

For analyses requiring equalized sequencing depth across samples, adapter/poly(A)-trimmed read 1 was downsampled to a fixed number of reads per sample using seqtk (v1.4) with a fixed random seed.

Reads (subsampled, where applicable, otherwise the trimmed read 1) were aligned to the human genome with STAR (v2.7.11b) in single-end mode, using a GRCh38 primary-assembly index built with an Ensembl release 109 annotation. Key alignment parameters included a maximum of 200 reported loci per multi-mapping read (--outFilterMultimapNmax 200), splice-junction overhang filtering (--alignSJoverhangMin 8, ––alignSJDBoverhangMin 1), and a maximum mismatch-to-mapped-length ratio of 0.6. Output BAM files were coordinate-sorted and indexed with SAMtools (v1.19.2).

PCR/optical duplicates arising from library amplification were removed based on UMI and alignment position using UMI-tools (v1.1.4) dedup, using the read’s NH (“number of hits”) tag to appropriately resolve duplicates among multi-mapping reads (--multimapping-detection-method=NH).

Gene-level read counts were obtained from the deduplicated BAM files with featureCounts (Subread v2.0.6), summarizing exon-level overlaps to gene_id using the same Ensembl 109 GTF, in forward-strand mode. Only reads assigned unambiguously to a single locus were counted.

Reads overlapping each of the 12 genes of the human globin gene complex (*HBQ1*, *HBZ*, *HBA2*, *HBG2*, *HBA1*, *HBM*, *HBZP1*, *HBE1*, *HBG1*, *HBD*, *HBBP1*, *HBB*) were counted on the deduplicated BAM (samtools view –c –L <gene bed>), excluding secondary alignments, and summed into a per-sample globin read fraction (globin reads / total reads).

#### Limit of quantification

Three healthy donors each collected three blood microsamples by finger prick using a safety lancet (VITREX STERILANCE® Lite III, 2.4 mm / 21 G or 1.8 mm / 26 G, Vitrex Medical) and pre-treated VAMS devices, giving a total of nine samples. After collection, the microsamples were dried at room temperature for at least 1 h before processing with the HemoPrint workflow. To reproduce the standard PRISMAseq conditions, in which 24 samples are pooled after first-strand cDNA synthesis, the nine microsamples were pooled with 15 additional samples derived from venous blood. The resulting library was sequenced on a NextSeq 2000 P2 flow cell (100 cycles) (Illumina).

Only sequencing data from the nine limit-of-quantification (LOQ) samples were analyzed. Reads were processed with the HemoPrint pipeline and downsampled with seqtk to 1, 2, 5, 8 and 16 million reads per sample. For each depth, UMI counts were converted to counts per million (CPM) with edgeR (v4.4.2) cpm(), using the total UMI count of each sample as library size. For each donor and gene, the mean CPM and the coefficient of variation (CV) were computed across the three technical replicates. A gene was retained for a donor if it had at least one count in all three replicates. The (mean CPM, CV) pairs of the three donors were pooled, and CV was modeled as a function of log10(mean CPM) by LOWESS [31] (base R lowess(), three robustifying iterations).

The LOQ was defined as the lowest CPM above which the fitted curve remained below a CV of 30%, located by linear interpolation at the last crossing of the 30% threshold. The smoothing span (f = 0.05, 0.10 or 0.15) was the lowest that gave a stable fit. 95% confidence intervals were obtained by resampling genes with replacement (200 bootstrap replicates). The LOQ in molecules was calculated as the LOQ in CPM multiplied by the mean library size at that depth and divided by 10^6^.

Replicate agreement was assessed for the genes above the LOQ at each depth (mean CPM of the donor ≥ LOQ). For each donor, the log2 CPM values of each of the three pairs of technical replicates were compared (nine pairs in total). Two measures were computed per pair: the coefficient of determination (r^2^) and the area left of the cumulative curve (ALC) [32], representing the mean absolute log2 fold change between replicates.

#### Capillary and venous blood transcriptomes

Venous blood was drawn from eight healthy donors into an EDTA tube. A 500-µL aliquot of EDTA blood was used to dip two pre-treated VAMS devices per donor. In addition, two pre-treated VAMS devices per donor were used to collect capillary microsamples by finger prick with the support of trained staff. Microsamples were stored at −20 °C until processing with the HemoPrint workflow. The cDNA library was sequenced on a NextSeq 2000 P2 flow cell (100 cycles) (Illumina).

Exploratory analysis and quality control were performed on the output of the HemoPrint pipeline. Reads were downsampled to 2 million per sample, and the globin read fraction and the number of genes detected per sample at or above the LOQ (at least 9 UMI counts) were evaluated. Principal component analysis (PCA) was performed with prcomp on log2(count + 1) values of the genes at or above the LOQ in every microsample, scaled to unit variance.

Gene counts from the downsampled data were TMM-normalized [33] with edgeR (v4.4.2) [34], and converted to log2 CPM. For differential gene expression analysis, genes were retained if they had at least 9 UMI counts in at least as many microsamples as the smaller blood-source group (15 microsamples), so that genes falling below the LOQ in one blood source were not excluded.

For each donor and blood source, log2 CPM values from the two technical microsample replicates were averaged into a single representative expression profile. For the Donor 2 venous sample, the single remaining replicate was used directly, because the other replicate was excluded. The squared Pearson correlation coefficient (r²) was then computed, per donor, between the condensed capillary and condensed venous expression profiles. To provide reference values, r² was also computed on the same genes between individual microsamples at three levels: between technical replicates of the same donor and blood source, between capillary and venous microsamples of the same donor, and between microsamples of different donors from the same blood source. To identify the genes underlying the lowest capillary–venous correlation (Donor 1), the difference in mean log2 CPM between capillary and venous microsamples was computed for each donor and gene, and the Donor 1 difference was expressed as a z-score relative to the differences in the other seven donors.

Differential gene expression between capillary and venous microsamples was tested with DESeq2 (v1.46.0) [28]. Because the two microsamples per donor and blood source are technical replicates, their counts were summed (collapseReplicates), giving one library per donor and blood source (16 libraries). This avoids treating technical replicates as independent observations, so that the blood-source effect is tested against its variation between donors. The model ∼ donor + blood source, with donor as a blocking factor (paired design; 7 residual degrees of freedom), was fitted, and the blood-source coefficient was tested with a Wald test. P-values were adjusted with the Benjamini–Hochberg procedure (false discovery rate, FDR) [29]. DESeq2’s independent filtering was disabled because genes had already been filtered. Log2 fold changes were shrunk with apeglm (v1.28.0) [35]; shrinkage affects the reported effect sizes only and leaves the Wald statistics and adjusted p-values unchanged. Genes were called significant at FDR < 0.05, and a stricter subset additionally required an absolute shrunken log2 fold change greater than 1. As a null reference, the analysis was repeated after swapping the capillary and venous labels within one or more donors. Because swapping the labels of all donors yields the same test, there are 128 distinct labellings, and all 127 alternatives to the observed labelling were tested. For each, the number of genes at FDR < 0.05 was recorded, and an exact permutation p-value was computed as the fraction of the 128 labellings, including the observed one, with at least as many significant genes as observed.

### Intra-day study

To evaluate the effect of time of day on the blood transcriptome, we conducted a study with 12 healthy volunteers. Participants used pre-treated VAMS devices to collect blood microsamples at eight designated timepoints (T) on the same day: T1, after waking and at least 10 h after the last meal; T2, 1.5 h after breakfast; T3, 3 h after breakfast; T4, 1.5 h after lunch; T5, 3 h after lunch; T6, immediately before sports; T7, within 15 min of finishing sports; and T8, immediately before sleep (**Figure 1**). Female participants were asked to perform the study on the fifth day after the start of menstrual bleeding, to synchronize hormonal status across participants and to avoid possible interference from ovulation. Meals were not standardized, and exercise modality, duration (at least 30 min) and intensity were self-selected and not recorded.

**Figure 1.**
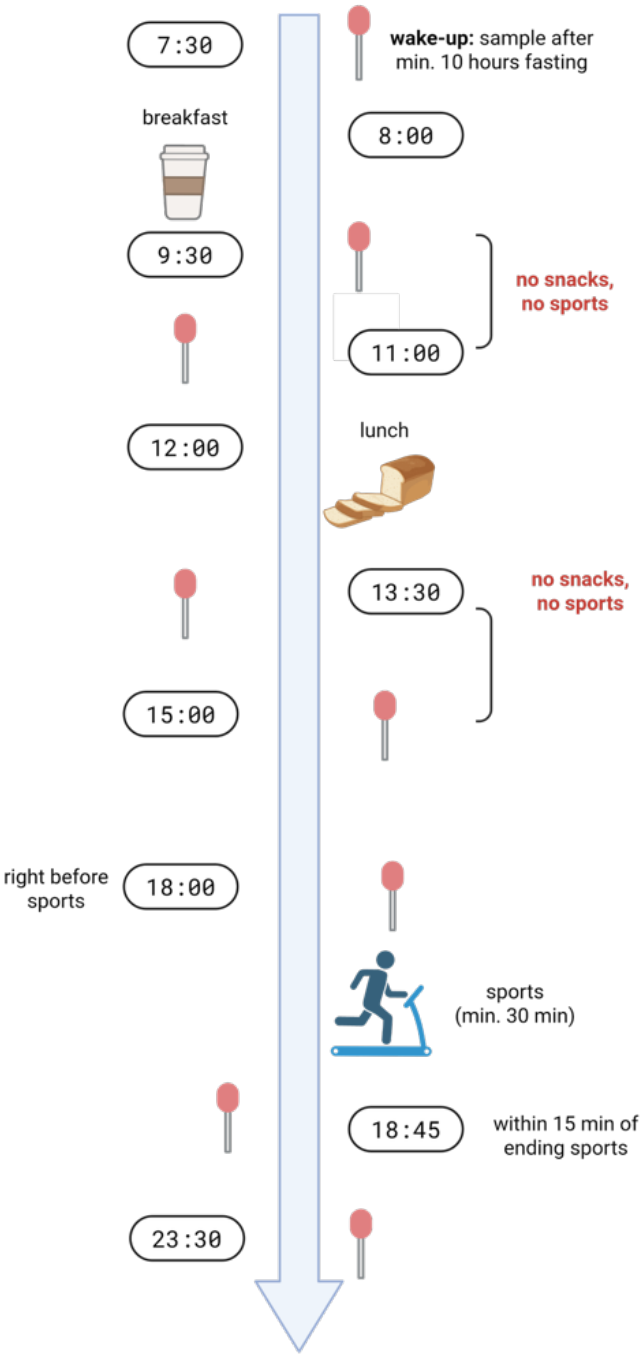
Sampling schedule of the intra-day study. Clock times are given as examples only. Figure created with BioRender.

Participants received one collection kit per four timepoints, supplied as a zip-lock bag containing a stabilizer-pre-treated 30 µL VAMS device in its case, two types of safety lancet (VITREX STERILANCE Lite III, 2.4 mm / 21 G and 1.8 mm / 26 G, Vitrex Medical), cotton wool, adhesive plasters and a desiccant sachet. Both lancet gauges were provided and participants used according to their preference.

Finger-prick collection followed the device manufacturer’s recommendations (Trajan Scientific and Medical). Participants washed their hands, massaged the finger to stimulate blood flow, and punctured it with the lancet of their choice; a different finger could be used at each timepoint. The first drop was wiped away with cotton wool, and the VAMS tip was then held against the next forming drop until the tip was completely red.

After collection, the device was returned to its case and placed in the zip-lock bag together with the desiccant sachet. Participants kept the samples at room temperature and delivered them to the laboratory at room temperature on the day following collection, so that the interval between collection and arrival did not exceed approximately 24 h. On arrival, samples were stored at −20 °C until processing with the HemoPrint workflow. The cDNA libraries were sequenced on a NextSeq 2000 P2 flow cell (100 cycles) (Illumina).

Sequencing data were processed with the HemoPrint pipeline, and reads were downsampled to 2 million per sample. Ensembl gene IDs in the resulting count matrices were mapped to gene symbols and biotypes with org.Hs.eg.db.

Differential expression and PCA diagnostics used a repeated-measures DESeq2 model, ∼ donor + timepoint, with donor (12 levels) as a fixed-effect blocking factor and timepoint (8 levels, “right after waking” as the reference) tested within-donor.

Genes were retained if they had at least 9 UMI counts (the LOQ) in at least as many samples as the smallest timepoint group (11 samples at waking). Library-size-normalized counts were variance-stabilized for visualization. PCA was run with and without donor adjustment to visualize the timepoint signal in isolation. To quantify the contributions of donor identity and sampling timepoint to total transcriptomic variance, we performed permutational multivariate analysis of variance (PERMANOVA) [36] with vegan::adonis2 (v2.7-3). Euclidean distances between samples were computed on the variance-stabilized counts of the 500 most variable genes.

Two complementary models were fitted. First, a two-term model (∼ donor + timepoint) was evaluated with marginal (type III) sums of squares and 999 free permutations, which attributes to each factor the variance it explains after accounting for the other and therefore separates the donor and timepoint contributions. Second, because the design is a repeated-measures one in which every donor contributes all eight timepoints, the timepoint effect was tested in isolation (∼ timepoint) using 999 permutations restricted within donor, so that samples were only exchanged between timepoints of the same individual. In this second model, significance is assessed by referring the observed pseudo-F to the permutation distribution of that same model.

In the differential expression analysis, four hypothesis-driven, pairwise contrasts were tested on the ∼ donor + timepoint DESeq2 model (v1.46.0): (1) Exercise — 15 min post-exercise vs. immediately pre-exercise (acute exercise response); (2) Breakfast 1.5 h — 1.5 h post-breakfast vs. waking (early post-prandial); (3) Breakfast 3 h — 3 h post-breakfast vs. waking (late post-prandial); (4) Circadian — evening (pre-sleep) vs. waking (cumulative within-day effect). Genes were called significant at Benjamini–Hochberg FDR (adjusted p-value) < 0.05. Log2 fold changes were shrunk with apeglm (v1.28.0) [35] for the three contrasts specified as named model coefficients (breakfast 1.5 h, breakfast 3 h, circadian) and with ashr (v2.2-63) [37] for the exercise contrast, which required the contrast= argument rather than a named coefficient.

Gene set enrichment analysis (GSEA) was performed using clusterProfiler::GSEA() (v4.14.6) [38,39] on genes ranked by the Wald statistic, tested against two gene set collections: MSigDB Hallmark (50 sets) [40] + Reactome (1839 sets) [41], and MSigDB GO Biological Process (7538 sets) [42,43], each restricted to gene sets of 15–500 genes, tested with 10,000 permutations and BH-adjusted at FDR < 0.05.

To assess whether timepoint effects reflected shifts in blood cell composition, cell-type fractions were estimated from the whole-blood transcriptome with quanTIseq (v1.14.0) and the TIL10 signature matrix [44], as implemented in quantiseqr (run_quantiseq(), signature_matrix = “TIL10”, is_tumordata = FALSE, scale_mRNA = TRUE). Deconvolution used all genes before LOQ filtering. Counts for Ensembl gene identifiers mapping to the same HGNC gene symbol were summed, globin transcripts were removed, and TMM normalization was applied before computing CPM values. Because PRISMAseq captures the 3′ end of polyadenylated transcripts, transcript length cannot be used to derive transcripts per million, and CPM values were used as input. quanTIseq output categories with a median of 0 were excluded.

An erythroid score was computed per sample as the mean z-score of the variance-stabilized expression of 12 non-globin erythroid genes above the LOQ (*ALAS2*, *BPGM*, *CA1*, *EPB42*, *FECH*, *GLRX5*, *SELENBP1*, *SLC25A37*, *SLC4A1*, *SPTA1*, *TMCC2* and *TRIM58*), and the globin share as the fraction of assigned counts derived from the 12 globin genes listed above. Within-donor changes in these variables were tested for the four contrasts with paired Wilcoxon signed-rank tests, with Benjamini–Hochberg adjustment across variables within each contrast, and within-donor associations of the erythroid score were assessed with Spearman correlation after subtracting each donor’s mean. As a sensitivity analysis, the DESeq2 model was refitted with the standardized neutrophil fraction as an additional covariate (∼ donor + neutrophil fraction + timepoint), and differential expression and GSEA (Hallmark + Reactome) were repeated for the breakfast and evening contrasts.

### Leukopenia study

This dataset comprised 60 samples (14 leukopenic and 46 non-leukopenic) from a blood microsample RNA-seq cohort of patients at UZ Ghent University Hospital. Pre-treated VAMS devices were dipped into aliquots of EDTA-anticoagulated venous blood collected from patients by the Clinical Biology group at UZ Ghent University Hospital. Leukopenia was defined from the complete blood count (CBC) as a white blood cell (WBC) count < 4.0 × 10⁹/L, the standard clinical lower limit of the reference range [45]. Hemoglobin concentration, platelet count and the absolute neutrophil, lymphocyte and monocyte counts were taken from the same CBC. Anemia was defined as hemoglobin < 13.0 g/dL in men and < 12.0 g/dL in women [46,47], and thrombocytopenia as a platelet count < 150 × 10⁹/L [48]. Cohort characteristics were compared between groups with two-sided Wilcoxon rank-sum tests for continuous variables and Fisher’s exact tests for categorical variables.

Microsamples were stored at −20 °C until processing with the HemoPrint workflow. Libraries were sequenced in two batches, on a NovaSeq X 1.5B flow cell (batch 1) and on a NextSeq 2000 P2 flow cell (batch 2; both Illumina and 100 cycles). Sequencing data were processed with the HemoPrint pipeline, and reads were downsampled to 2 million per sample. Ensembl gene IDs in the resulting count matrices were mapped to gene symbols and biotypes with org.Hs.eg.db.

Gene counts were normalized using DESeq2 median-of-ratios size factors (v1.46.0). PCA was performed on log2 CPM values of the 500 most variable genes across the 60 samples.

The 12 globin genes (*HBA1*, *HBA2*, *HBB*, *HBD*, *HBE1*, *HBG1*, *HBG2*, *HBM*, *HBQ1*, *HBZ*, *HBBP1* and *HBZP1*) were removed before filtering, and genes were then retained if they had at least 9 UMI counts (the LOQ) in at least as many samples as the smaller group (14 leukopenic samples).

Differential expression between leukopenic and non-leukopenic samples was tested with DESeq2 (negative-binomial generalized linear model, Wald test) using the design ∼ group + batch + sex, which adjusts for sequencing batch and donor sex. P-values were adjusted for multiple testing with the Benjamini–Hochberg procedure, and genes were called significant at FDR < 0.05 and, at a more permissive threshold, FDR < 0.10. Log2 fold changes were shrunk with apeglm (v1.28.0), which applies a heavy-tailed Cauchy prior so that estimates for genes with low counts or high dispersion are drawn toward zero while well-supported large effects are retained. Shrinkage affects the reported effect sizes only and leaves the Wald statistics and adjusted p-values unchanged.

GSEA was performed with clusterProfiler::GSEA() (v4.14.6). Every gene tested in the primary DESeq2 model with a non-missing Wald statistic was ranked from most positive to most negative statistic (where multiple Ensembl gene IDs mapped to the same gene symbol, the one with the larger absolute Wald statistic was retained, so each symbol contributed a single ranked value). This ranking was tested against two MSigDB gene set collections, retrieved via the msigdbr package (v26.1.1): the Hallmark collection (50 broad, non-redundant gene sets), and the ImmuneSigDB collection (MSigDB C7; immune cell state and stimulus signatures curated from published immunology studies) [49]. Gene sets were considered significantly enriched at a Benjamini–Hochberg-adjusted p-value (FDR) < 0.05, with positive normalized enrichment scores (NES) indicating enrichment in leukopenic samples and negative NES indicating enrichment in non-leukopenic samples.

Cell-type composition was estimated with quanTIseq as described for the intra-day study. Estimated fractions were compared between leukopenic and non-leukopenic samples with two-sided Wilcoxon rank-sum tests, and p-values were adjusted across the retained cell-type categories with the Benjamini–Hochberg procedure. To characterize the unassigned (*Other*) fraction, all genes were ranked by their Spearman correlation with the *Other* fraction across the 60 samples, and this ranking was tested against the MSigDB Hallmark collection by pre-ranked GSEA. To assess agreement with the matched blood counts, the estimated neutrophil fraction and the summed lymphoid fractions (B cells, NK cells, CD8⁺ T cells, and regulatory T cells) were compared with the neutrophil and lymphocyte counts expressed as a percentage of the WBC count by Spearman correlation, excluding samples without a differential count. The association of the *Other* fraction with WBC count and hemoglobin was assessed by Spearman correlation and by partial Spearman correlation, computed as the Pearson correlation of rank residuals after regressing out the other variable.

## Results

### Storage conditions

RNA is an unstable molecule whose integrity depends strongly on conditions such as temperature and storage duration. We therefore evaluated how storage temperature, storage duration, and optional pre-treatment of the VAMS tip with an RNA stabilizer affect RNA quality in blood microsamples. All three factors affected RNA integrity, and their effects were interdependent, including a significant three-way interaction (p = 1.1 × 10⁻⁵) (**Figure 2A**). One pre-treated microsample stored at 4 °C for 21 days yielded no RNA and was excluded from all analyses.

**Figure 2.**
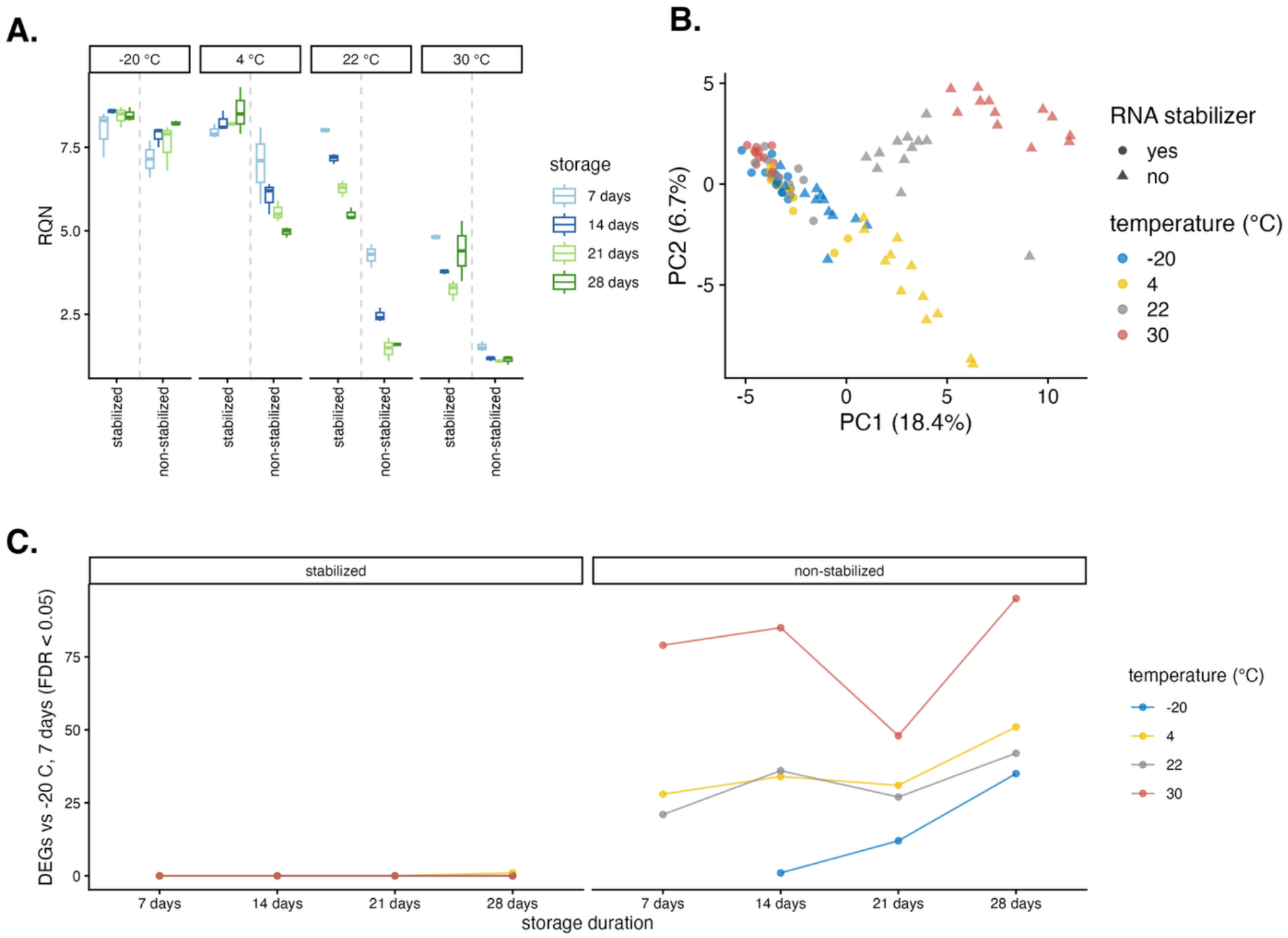
Effect of storage temperature, storage duration and RNA stabilizer on RNA integrity and gene expression in VAMS blood microsamples. (A) RNA integrity, measured as the RNA quality number (RQN; Fragment Analyzer), by storage temperature, RNA-stabilizer pre-treatment (x-axis) and storage duration (colors). (B) Principal component analysis (PCA) of variance-stabilized gene RNA-seq counts, colored by storage temperature and shaped by RNA-stabilizer pre-treatment. The percentage of variance explained by PC1 and PC2 is shown on the axes. RT, room temperature (22 °C). (C) Number of differentially expressed genes (FDR < 0.05) between each storage condition and microsamples of the same pre-treatment group stored for 7 days at −20 °C.

Microsamples stored at −20 °C retained high integrity throughout the four weeks under both conditions, averaging RQN 8.37 with pre-treatment and 7.70 without; the difference (0.23 to 0.85 RQN units) was not significant after correction across the sixteen temperature-by-duration comparisons. Freezing therefore preserves integrity irrespective of pre-treatment.

Away from the freezer, pre-treatment had a significant positive impact, and its benefit depended on temperature. At 4 °C, pre-treated microsamples held an essentially constant RQN for the full four weeks (7.97, 8.27, 8.20 and 8.57 at 7, 14, 21 and 28 days) while untreated microsamples declined from 7.00 to 4.97 (−0.66 units per week, p = 5.3 × 10⁻⁵). Pre-treated microsamples at 4 °C were indistinguishable from frozen controls at every duration (differences −0.30 to +0.10 RQN units, all p ≥ 0.45) and equivalent to −20 °C within a margin of 1.0 RQN unit.

At 22 °C, pre-treated microsamples retained high-quality RNA after one week (mean RQN 8.0), equivalent to frozen storage within the same margin, whereas untreated microsamples had a mean RQN of 3.9. After the first week, the rate of decline at 22 °C was almost identical with and without pre-treatment (−0.85 against −0.90 units per week), while the level differed by 2.1 to 5.7 units. Although storage at 30 °C was damaging under both conditions, pre-treatment retained an advantage of 2.13 to 3.30 RQN units.

Gene expression measured on the same microsamples showed a consistent pattern. In a principal component analysis of variance-stabilized counts (**Figure 2B**), pre-treated microsamples clustered together regardless of storage temperature or duration, whereas untreated microsamples moved away from this cluster along PC1 (18.4% of variance) when stored above −20 °C, most markedly at 30 °C. Untreated microsamples stored at −20 °C remained close to the pre-treated cluster, and PC2 (6.7%) separated untreated microsamples stored at 4 °C from those stored at 22 °C and 30 °C. The main axis of variation therefore reflects storage-related changes that were largely confined to untreated microsamples, rather than an effect of the stabilizer itself.

To quantify the effect of storage on individual genes, we compared each storage condition with microsamples of the same pre-treatment group stored for 7 days at −20 °C (**Figure 2C**; **Supplementary Table S1**). With pre-treatment, storage had little or no detectable effect on gene expression: of 11,356 genes tested, none was differentially expressed in 14 of the 15 conditions, including four weeks at 30 °C, and one was differentially expressed after 28 days at 4 °C (FDR < 0.05). Pre-treated microsamples correlated with the reference as closely as replicates stored at −20 °C correlated with each other (mean Pearson’s r, 0.89–0.92 in both cases). The exception was two of the three microsamples stored at 4 °C for 28 days, which correlated less closely (r ≈ 0.81). Their RNA integrity was high (RQN 9.3 and 7.9), but their Fragment Analyzer profiles revealed an extremely low RNA concentration, which likely reduced library complexity and increased technical noise. Without pre-treatment, every storage condition differed from the reference. Even at −20 °C, the number of differentially expressed genes increased from 1 after 14 days to 12 after 21 days and 35 after 28 days, and it reached 21–51 at 4 °C and 22 °C and 48–95 at 30 °C. Untreated replicates were also less similar to each other than pre-treated replicates (r = 0.80–0.90 against 0.89–0.92 at −20 °C).

A direct comparison of pre-treated and untreated microsamples within each storage condition confirmed that the stabilizer itself does not detectably alter the measured transcriptome (**Supplementary Table S2**). At −20 °C, the two groups differed by at most one gene at any storage duration. At higher temperatures, they differed by 24–61 genes at 4 °C, 24–39 at 22 °C and 68–114 at 30 °C, most of which (61–93% per condition) were higher in untreated microsamples.

In summary, pre-treating the VAMS tip with an RNA stabilizer makes storage outside a freezer possible. RNA integrity was indistinguishable from frozen storage for four weeks at 4 °C and for approximately one week at 22 °C, and the gene expression profiles of pre-treated microsamples remained essentially unchanged relative to frozen microsamples for four weeks at every temperature tested, up to 30 °C.

### Limit of quantification

To define the expression range over which HemoPrint measures genes precisely, we determined its limit of quantification (LOQ) from full-workflow technical replicates: three microsamples from each of three healthy volunteers, each independently extracted, prepared and sequenced, and downsampled to 1, 2, 5, 8 and 16 million reads. The LOQ was defined as the lowest expression level above which the LOWESS-fitted coefficient of variation (CV) between each donors’ replicates remained below 30% CV (**Supplementary Figure 1A**).

Expressed in CPM, the LOQ decreased with sequencing depth, from 29.3 CPM at 1 million reads to 21.9 at 2 million, 15.9 at 5 million, 15.0 at 8 million, and 13.3 at 16 million (**Supplementary Figure 1B**). Converted to unique molecules per gene (using the UMIs incorporated into each cDNA molecule), the LOQ was constant at 8.4–9.0 molecules at every depth (**Supplementary Figure 1C**). This LOQ corresponds to the Poisson counting limit: CV = 1/√n gives 30 % at ∼11 molecules, but because the SD estimated from three replicates underestimates the true SD by ∼11 % on average (E[s] ≈ 0.886σ), the expected triplicate CV reaches 30 % at ∼9 molecules. At the depth of 2 million reads used throughout this study, about 3600 genes per donor were above the LOQ (3148 in all three donors), rising to about 4550 at 5 million and 5290 at 16 million reads, with the three donors differing by less than 5% at every depth (**Supplementary Figure 1D**). For highly expressed genes (above ∼1000 CPM), the CV reached a technical floor of 5–8%, reflecting the residual variability of blood collection, RNA extraction, and library preparation.

Technical replicates agreed closely for genes above the LOQ. At 2 million reads, the r^2^ of log2 CPM between pairs of replicates was 0.884 on average (0.860–0.906 across the nine replicate pairs; **Supplementary Figure 1E**). Replicates differed by an average of 0.39 log2 units (1.31-fold; ALC, 0.36–0.44; **Supplementary Figure 1F**), and only 6.6% of genes differed by more than two-fold. Donor 1, which had the smallest libraries, showed the lowest agreement (r^2^ = 0.860–0.874). For a fixed set of genes (those above the LOQ at every depth), agreement improved with depth, from r^2^ = 0.874 and ALC = 0.40 at 1 million reads to 0.900 and 0.35 at 2 million and 0.936 and 0.27 at 16 million, while the share of genes differing by more than two-fold fell from 7.0% to 1.8%.

### Capillary and venous blood transcriptomes

Most standard blood analyses rely on venous blood samples. We therefore investigated whether the transcriptomic profile captured from a capillary blood microsample is consistent with that from venous blood.

We applied the HemoPrint workflow to matched venous and capillary microsamples from eight donors (four female [50%]; mean age, 27.6 years; RNA yields in **Supplementary Table S3**). Sequencing data were downsampled to 2 million reads per sample. The donor 2 venous replicate with the lowest RNA concentration (1.7 ng/µL) was excluded because it yielded less than 300,000 uniquely mapped reads (**Supplementary Figure 2**).

In the remaining samples, an average of 2564 genes per microsample were at or above the LOQ (at least 9 UMI counts; **Figure 3B**), and globin transcripts accounted for a mean of 9.4% of all reads (**Figure 3A**). In a PCA of the 1015 genes at or above the LOQ in every microsample, samples separated by donor sex along the second principal component (12% of variance), whereas blood source did not separate them on either of the first two components (**Figure 3C**).

**Figure 3.**
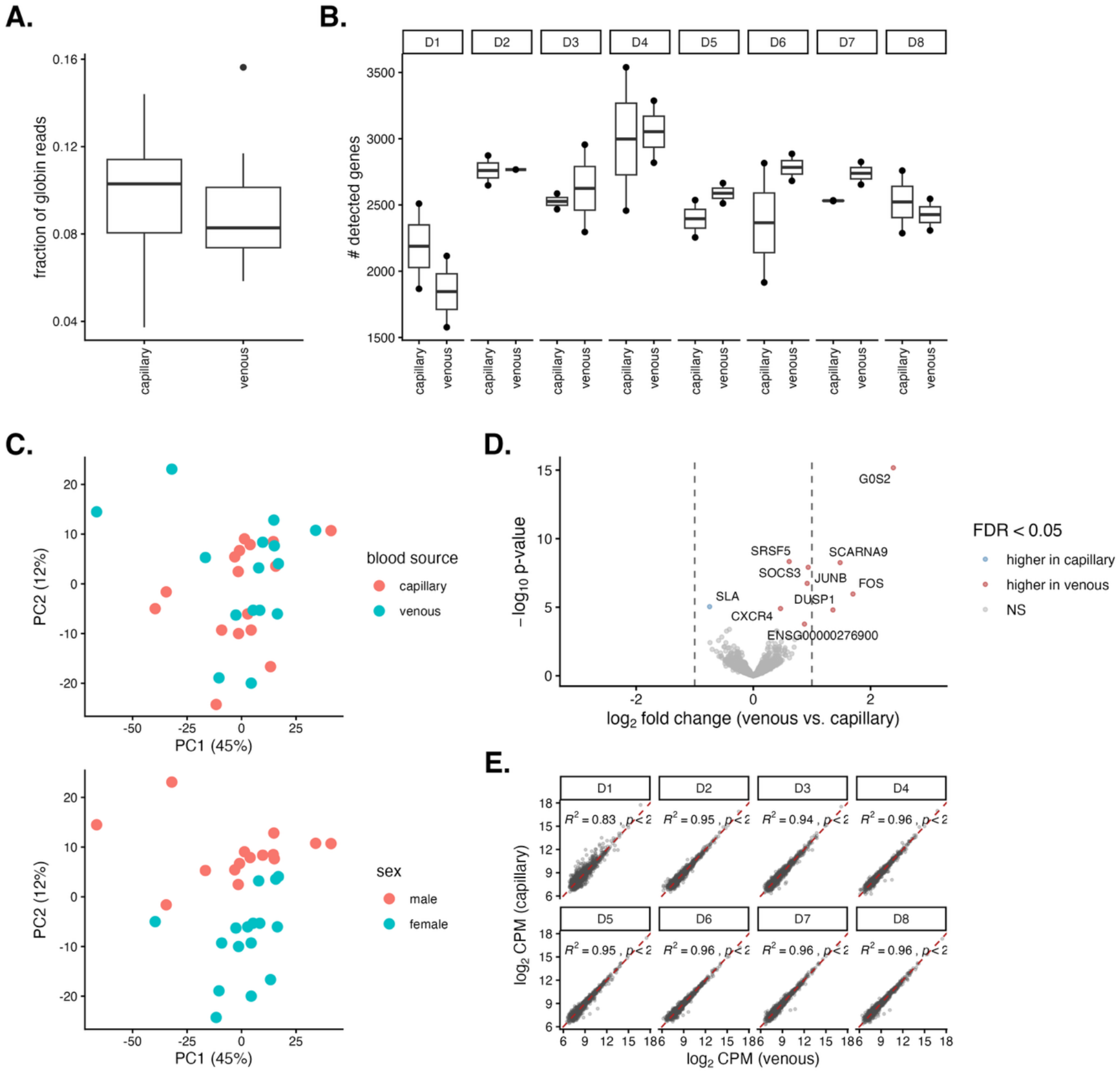
Capillary and venous VAMS microsamples give comparable transcriptomes. (A) Fraction of sequencing reads mapping to globin genes in capillary and venous microsamples. (B) Number of genes at or above the LOQ (at least 9 UMI counts) per microsample, by donor and blood source. (C) PCA of all microsamples based on the 1015 genes at or above the LOQ in every microsample, colored by blood source (top) and by donor sex (bottom). The percentage of variance explained by each component is shown on the axes. (D) Volcano plot of differential gene expression between venous and capillary microsamples (DESeq2 Wald test, model ∼ donor + blood source, technical replicates summed per donor and blood source). Dashed lines mark |log2 fold change| = 1. Genes with FDR < 0.05 are colored by the blood source in which they are higher; all other genes (NS) are shown in gray. (E) Per-donor comparison of gene expression (log2 CPM) between capillary and venous microsamples, with technical replicates averaged within each blood source. The red dashed line is the identity line (y = x). Squared Pearson correlation coefficients (r²) and p-values are shown in each panel.

To further assess concordance between the two blood sources, we condensed technical replicates into a single representative expression profile per donor and blood source and correlated the capillary and venous profiles within each donor. Capillary and venous transcriptomes were highly correlated within each donor (r² = 0.83–0.96, median r² = 0.95; **Figure 3E**). To place these values in context, we computed r² between individual microsamples on the same genes (**Supplementary Figure 3**). Technical replicates from the same donor and blood source, which indicate the highest agreement the workflow can reach, correlated at a mean r² of 0.92 (range 0.88–0.94), and microsamples from different donors and the same blood source at 0.85 (0.60–0.91). Capillary and venous microsamples from the same donor correlated at 0.90 (0.76–0.94), close to the replicate level, and for seven of the eight donors the capillary–venous r² was within 0.02 of the donor’s own replicate r². Capillary microsampling therefore captures a transcriptomic profile consistent with that obtained from venous blood.

Donor 1 was the exception (r² = 0.83 between condensed profiles and 0.76–0.81 between individual microsamples) (**Supplementary Figure 3**). Its replicates agreed within each blood source (r² = 0.91 for capillary and 0.88 for venous microsamples), so the lower value did not result from a single deviating microsample. Instead, both venous microsamples of Donor 1 differed from those of the other donors (mean r² with the other donors’ venous microsamples, 0.70 and 0.72, compared with 0.87 for its capillary microsamples against the other donors’ capillary microsamples).

To formally test for systematic differences between the two blood sources, we performed differential gene expression analysis with technical replicates summed per donor and blood source, blocking on donor. Of 2532 genes tested after low-count filtering, 10 (0.4%) were differentially expressed between blood sources at FDR < 0.05 (**Figure 3D**): 9 were higher in venous and one, *SLA*, was higher in capillary microsamples. None of the 127 alternative labellings obtained by swapping capillary and venous labels within donors reached this number (median 0 genes, range 0–7; exact permutation p = 0.008), indicating a genuine but limited blood-source effect. The four genes with an absolute log2 fold change greater than 1 were all higher in venous samples: *G0S2*, *FOS*, *DUSP1*, and *SCARNA9* (**Figure 3D**). The other venous-higher genes included the immediate-early and stress-response genes *JUNB*, *SOCS3* and *CXCR4*. *SLA* differed by less than two-fold (log2 fold change, −0.66), and no keratin genes were differentially expressed, which argues against carry-over of skin cells from the finger prick.

### Intra-day study

Of the 96 samples collected from 12 donors (seven female [58%]; mean age, 33.4 years) across eight intra-day timepoints, 95 were included in downstream analyses. Library preparation of one waking (T1) sample failed, and three samples yielded fewer than 2 million raw reads before downsampling; they were retained but flagged in the per-sample quality-control assessment (**Supplementary Figure 4**).

After filtering, 4736 genes were retained. Principal component analysis of the 500 most variable genes revealed a pronounced donor-specific structure, with samples clustering predominantly by individual (**Figure 4A**) rather than by sampling timepoint (**Figure 4B**). The variance partition quantified this. In a marginal PERMANOVA on the same 95 samples (94 total degrees of freedom), donor identity explained 70.8% of the total transcriptomic variance (pseudo-F = 19.56, p = 0.001), sampling timepoint explained 4.0% (pseudo-F = 1.75, p = 0.001), and 25.0% remained unexplained.

**Figure 4.**
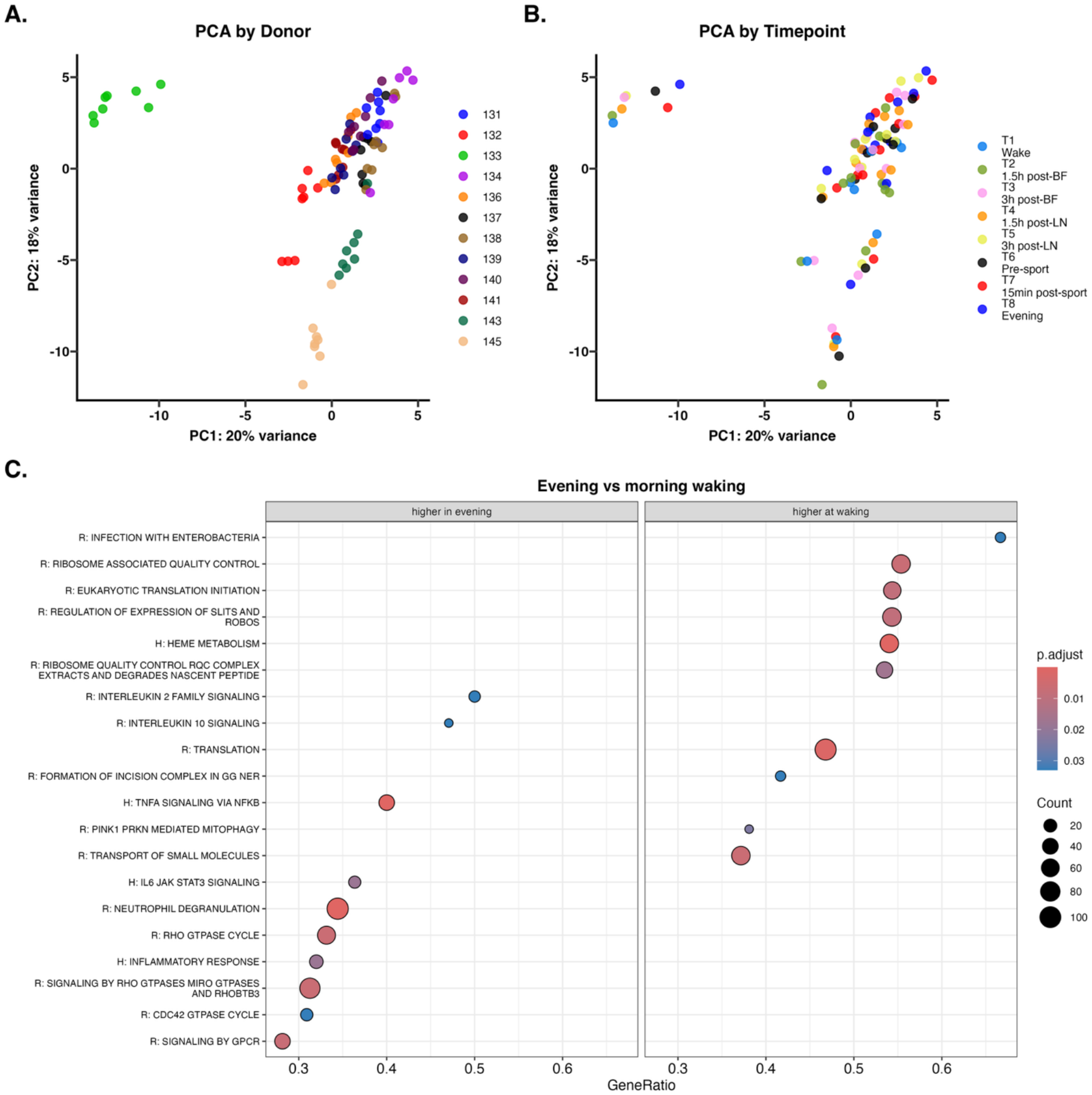
Intra-day variation in the blood transcriptome. (A) PCA of the 500 most variable genes, with samples colored by donor, showing that inter-individual differences are the major source of transcriptomic variation. (B) PCA of the same samples colored by sampling timepoint, illustrating the comparatively weak separation associated with intra-day sampling time. (C) Gene set enrichment analysis (GSEA) of the evening-versus-waking contrast (Hallmark and Reactome gene sets). Genes were ranked by the DESeq2 Wald statistic. The 10 most significant gene sets (FDR < 0.05) enriched in the evening (positive normalized enrichment score, NES) and at waking (negative NES) are shown in separate panels. The x-axis shows the gene ratio, the fraction of the gene set’s genes in the leading edge. Dot size shows the number of leading-edge genes, and color shows the adjusted p-value.

Because every donor contributed all eight timepoints, we additionally tested the timepoint effect with permutations restricted within donor. This confirmed a reproducible but comparatively modest within-day effect (R² = 4.2%, pseudo-F = 0.542, p = 0.001, the smallest value attainable with 999 permutations). The pseudo-F is below 1 in this model because donor is not fitted as a term and its variance is retained in the residual. The full output of both models is given in **Supplementary Table S4**.

Differential expression analysis further demonstrated that the magnitude of transcriptional changes varied substantially across intra-day perturbations. The largest number of differentially expressed genes was observed for the circadian comparison between evening and waking, with 49 genes reaching an FDR < 0.05, of which 15 were upregulated and 34 downregulated in the evening. *MYADM* showed the strongest differential signal among the upregulated genes (adjusted p ≈ 5 × 10⁻⁸). At 3 h after breakfast, 10 genes were differentially expressed relative to waking, 6 upregulated and 4 downregulated. *ERGIC1*, *RGS2*, *LILRA5*, *FOSL2*, *CLEC4E* and *VNN2* were upregulated, whereas *IL7R*, *GIMAP7*, *MIER1* and *REST* were downregulated. At 1.5 h after breakfast, four genes reached statistical significance, with *RGS2* and *DCAF12* upregulated and *LTB* and *TRAC* downregulated. In contrast, no individual gene reached an FDR < 0.05 in the comparison between samples collected 15 min after exercise and immediately before exercise. Differentially expressed genes for the breakfast 1.5 h, breakfast 3 h and evening-versus-waking contrasts are reported in **Supplementary Tables S5–S7**.

Gene set enrichment analysis identified more consistent changes than single-gene testing. Across the Hallmark and Reactome collections, 29, 51 and 91 gene sets were significantly enriched (FDR < 0.05) in the evening-versus-waking, breakfast 1.5 h and breakfast 3 h contrasts, respectively, whereas none reached significance in the exercise contrast. In the evening-versus-waking comparison, pathways related to inflammatory and innate immune signaling were enriched in evening samples, including TNFα signaling via NF-κB (NES = 2.24), IL6–JAK–STAT3 signaling (NES = 1.95), inflammatory response (NES = 1.83) and neutrophil degranulation (NES = 1.94) (**Figure 4C**). Heme metabolism was the most strongly enriched gene set toward waking (NES = −3.00, FDR = 6.9 × 10⁻⁸). A similar innate immune signature was observed after breakfast, with neutrophil degranulation enriched at both 1.5 h (NES = 2.35) and 3 h (NES = 2.45), together with TNFα signaling via NF-κB (NES = 1.73 and 1.86) and, at 3 h, by inflammatory response (NES = 1.76). The strongest enrichments in both postprandial contrasts, however, were translation-related pathways enriched toward waking, led by eukaryotic translation initiation (NES = −3.11 at 1.5 h and −3.06 at 3 h).

The postprandial response was additionally characterized by enrichment of pathways related to platelet activity and hemostasis. Complement was enriched at both 1.5 h (NES = 2.18) and 3 h (NES = 1.99) after breakfast, as were hemostasis (NES = 1.55 and 1.82) and platelet activation, signaling and aggregation (NES = 1.57 and 1.56), whereas coagulation reached significance only at 1.5 h (NES = 1.90). None of these pathways was significantly enriched in the evening-versus-waking comparison.

GSEA against the GO Biological Process collection gave consistent results. A total of 148, 123, and 67 significantly enriched terms (FDR < 0.05) were identified for the breakfast 1.5 h, breakfast 3 h, and evening-versus-waking contrasts, respectively. Both post-breakfast comparisons were dominated by processes related to cytoplasmic translation and ribosome biogenesis, which were enriched toward the waking state. In the circadian comparison, proteasomal and ubiquitin-dependent protein catabolic processes were similarly enriched toward waking, whereas processes related to T-cell activation, cell adhesion, and immune-system activity were enriched toward evening. The results of the GSEA for each of the tested contrasts reporting significant results are provided as **Supplementary Tables S8–S13**.

To assess the contribution of blood cell composition, the neutrophil fraction was estimated by deconvolution. Because the TIL10 signature was derived from tumor-infiltrating immune cells, it does not resolve all circulating cell populations in whole blood: CD4⁺ T cells, monocytes and M1 macrophages were estimated at a median fraction of 0, and the dendritic-cell and M2-macrophage estimates likely absorb monocyte-derived signal. Only the neutrophil fraction was therefore interpreted, and only as within-donor changes; the other estimates are reported for completeness.

Within donors, the estimated neutrophil fraction was higher than at waking 1.5 h after breakfast (median +7.1 percentage points; 10 of 11 donors), 3 h after breakfast (+7.8 points; 10 of 11 donors) and in the evening (+9.4 points; 7 of 11 donors), although none of these differences remained significant after correction across cell types (**Supplementary Figure 5**). In a sensitivity analysis that included the neutrophil fraction as a covariate, most differentially expressed genes and the enrichment of innate immune, complement and platelet-related gene sets were no longer significant, whereas heme metabolism remained enriched toward waking in the evening contrast (NES = −2.67, FDR = 6.9 × 10⁻⁸). The erythroid score was lower in the evening than at waking in all 11 donors (p = 0.004), as was the globin share of reads in 10 of 11 donors (p = 0.007). Within donors, the erythroid score correlated with the globin share (Spearman ρ = 0.64) but only weakly and not significantly with the estimated neutrophil fraction (ρ = −0.17), and not with total counts (ρ = 0.01) (**Supplementary Table S14**).

Together, these analyses show that intra-day transcriptional variation is detectable despite the dominant contribution of inter-individual differences, with the strongest pathway-level changes associated with time of day and food intake and largely accompanied by a higher estimated neutrophil fraction.

### Leukopenia study

Leukopenic and non-leukopenic individuals did not differ significantly in age (p = 0.20), sex distribution (36% vs. 24% female, p = 0.49) or RNA concentration (p = 0.80) (**Table 1**). In contrast, anemia (hemoglobin < 13.0 g/dL in men and < 12.0 g/dL in women [46,47]) was considerably more frequent in leukopenic than in non-leukopenic individuals (9 of 14 [64%] vs. 1 of 46 [2%], p = 1.2 × 10⁻⁶; Fisher’s exact test), and median hemoglobin was lower (11.8 vs. 14.6 g/dL, p = 1.1 × 10⁻⁵; Wilcoxon rank-sum test) (**Table 1**). Most leukopenic patients also had cytopenias in more than one lineage (10 of 14, of whom four had leukopenia, anemia and thrombocytopenia), and their neutrophil, lymphocyte, monocyte and platelet counts were all lower than in non-leukopenic samples, with a proportionally larger reduction in lymphocytes (median 0.45 vs. 2.17 × 10⁹/L) than in neutrophils (1.29 vs. 3.57 × 10⁹/L) (**Table 1**).

**Table 1.** Cohort characteristics. Continuous variables are shown as median [IQR]; p-values are from Wilcoxon rank-sum tests for continuous variables and Fisher’s exact tests for categorical variables. Anemia: hemoglobin < 13.0 g/dL in men and < 12.0 g/dL in women [46,47]; thrombocytopenia: platelets < 150 × 10⁹/L [48]; cytopenia in ≥ 2 lineages: at least two of leukopenia, anemia and thrombocytopenia. Differential counts were missing for one (neutrophils, monocytes) or two (lymphocytes) non-leukopenic samples.

| **characteristic** | **non-leukopenic** | **leukopenic** | **p** |
|---|---|---|---|
| **n** | 46 | 14 | - |
| **female, n (%)** | 11 (24%) | 5 (36%) | 0.49 |
| **age, years** | 47.0 [35.5–57.8] | 57.5 [35.0–66.0] | 0.20 |
| **RNA concentration, ng/µL** | 16.9 [13.9–23.9] | 17.9 [13.7–20.4] | 0.80 |
| **sequencing batch 2, n (%)** | 5 (11%) | 1 (7%) | 1.00 |
| **WBC, ×10<sup>9</sup>/L** | 6.7 [5.1–7.7] | 2.3 [2.1–3.1] | <0.001 |
| **Anemic (Hb < 13 g/dL in men, < 12 g/dL in women)** | 1 (2%) | 9 (64%) | 1.2 × 10<sup>−6</sup> |
| **Hb, g/dL** | 14.6 [14.0–15.7] | 11.8 [10.8–13.6] | 1.1 × 10<sup>−5</sup> |
| **neutrophils, ×10<sup>9</sup>/L** | 3.57 [2.55–4.39] | 1.29 [0.87–1.60] | <0.001 |
| **lymphocytes, ×10<sup>9</sup>/L** | 2.17 [1.69–2.57] | 0.45 [0.30–0.88] | <0.001 |
| **monocytes, ×10<sup>9</sup>/L** | 0.53 [0.45–0.65] | 0.31 [0.20–0.45] | <0.001 |
| **platelets, ×10<sup>9</sup>/L** | 240 [209–263] | 177 [147–233] | 0.001 |
| **thrombocytopenia, n (%)** | 1 (2%) | 5 (36%) | 0.002 |
| **cytopenia in ≥ 2 lineages, n (%)** | 0 (0%) | 10 (71%) | - |

In an unsupervised PCA of the 60 samples (500 most variable genes), leukopenic and non-leukopenic samples separated significantly along both PC1 (31.4% of variance, p =0.0004) and PC2 (10.4% of variance, p = 0.0013; Wilcoxon rank-sum test; **Figure 5A**). This indicates that leukopenia status is a major axis of variation in this dataset.

**Figure 5.**
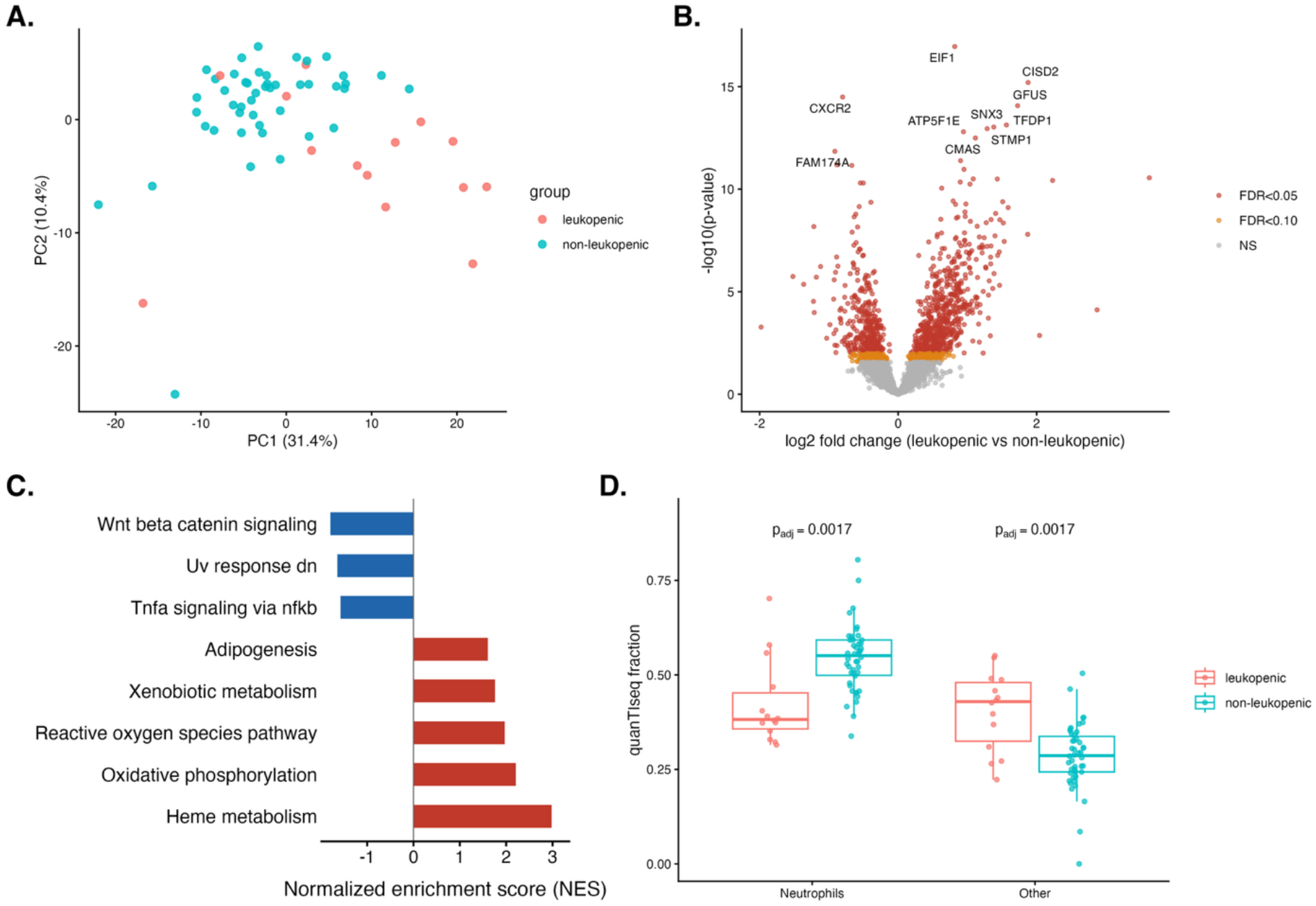
Whole-blood microsample transcriptomes distinguish leukopenic from non-leukopenic samples. (A) Unsupervised PCA of the 60 samples (46 non-leukopenic, 14 leukopenic; 500 most variable genes). (B) Volcano plot of leukopenic versus non-leukopenic samples (DESeq2 Wald test, design ∼ group + batch + sex). Orange, FDR < 0.10; red, FDR < 0.05; the top 10 genes are labeled. (C) GSEA of MSigDB Hallmark gene sets significant at FDR < 0.05. Bars show NES; positive values (red) indicate enrichment in leukopenic samples and negative values (blue) enrichment in non-leukopenic samples. Eight of the 48 tested Hallmark gene sets reached significance. (D) quanTIseq derived fractions of neutrophils and *Other* cell types in leukopenic and non-leukopenic individuals.

A total of 964 of 4780 tested genes (20.2%) were differentially expressed between leukopenic and non-leukopenic samples at FDR < 0.05 (1261 at FDR < 0.10; **Figure 5B**). Of these, 341 were lower and 623 higher in leukopenic samples; the ten most significant downregulated genes in leukopenic patients are shown in **Table 2**.

**Table 2.** Ten most significant genes downregulated in leukopenic samples. Genes are ranked by Benjamini–Hochberg-adjusted p-value (FDR).

| **gene** | **log<sub>2</sub>FC** | **FDR** |
|---|---|---|
| ***CXCR2*** | −0.78 | 5.1 × 10<sup>−12</sup> |
| ***FAM174A*** | −0.88 | 6.8 × 10<sup>−10</sup> |
| ***CPPED1*** | −0.85 | 2.6 × 10<sup>−9</sup> |
| ***SORL1*** | −0.64 | 2.6 × 10<sup>−9</sup> |
| ***TXNIP*** | −0.52 | 1.1 × 10<sup>−8</sup> |
| ***CXCR4*** | −0.49 | 1.1 × 10<sup>−8</sup> |
| ***PTPRC*** | −0.38 | 8.0 × 10<sup>−8</sup> |
| ***TGFBR2*** | −0.54 | 1.2 × 10<sup>−7</sup> |
| ***ZFP36L2*** | −0.58 | 2.4 × 10<sup>−7</sup> |
| ***LITAF*** | −0.61 | 3.1 × 10<sup>−7</sup> |

Gene set enrichment analysis was run on the full gene list ranked by the leukopenic-versus-non-leukopenic statistic, so that positive normalized enrichment scores (NES) denote programs enriched in leukopenic samples. Eight of 48 testable Hallmark sets reached significance (FDR < 0.05) (**Figure 5C**). Five were enriched in leukopenic samples and were dominated by an erythroid and mitochondrial signature: heme metabolism (NES = 2.98, FDR = 1.86 × 10⁻^28^), oxidative phosphorylation (NES = 2.21, FDR = 2.36 × 10⁻^9^), reactive oxygen species pathway (NES = 1.97, FDR = 0.004), xenobiotic metabolism (NES = 1.76, FDR = 0.010) and adipogenesis (NES = 1.60, FDR = 0.037). The heme metabolism leading edge comprised canonical erythroid genes (*ALAS2, AHSP, SLC25A37, SLC4A1, SPTA1, SPTB, EPB42, ANK1, KLF1, FECH, UROD, BLVRB*). Most leukopenic patients were also anemic (**Table 1**), so this erythroid signal may reflect both a larger share of reticulocyte-derived transcripts in the whole-blood RNA pool when leukocytes are depleted and, in some patients, increased erythropoiesis in response to anemia; without reticulocyte counts, our data cannot separate these contributions.

Three sets were enriched in non-leukopenic samples: TNFα signaling via NF-κB (NES = −1.58, FDR = 0.015), whose leading edge consisted of immediate-early and myeloid activation genes (*IL1B, CEBPB, ZFP36, FOSB, PER1, PPP1R15A, NINJ1, KLF2*), UV response (down) (NES = −1.64, FDR = 0.039) and Wnt/β-catenin signaling (NES = −1.79, FDR = 0.046).

When evaluating the ImmuneSigDB collection, 341 of 4819 sets were significant (FDR < 0.05), 139 enriched in leukopenic and 202 in non-leukopenic samples (**Supplementary Table S15**). Of the 133 sets referencing neutrophils, 23 were significant (19 enriched in non-leukopenic samples, 4 in leukopenic), and all those that compared neutrophils with another immune cell type placed neutrophil-high genes in the non-leukopenic group. Because these sets were curated from unrelated experiments, their recovery constitutes an unsupervised read-out of the reduced neutrophil representation that defines the leukopenic group.

Taken together, the enrichment results recover the expected shift in cellular composition, namely a loss of neutrophil-derived transcripts and a relative gain of erythroid and oxidative-metabolism transcripts, directly from the ranked whole-blood microsample transcriptome.

To evaluate heterogeneity among leukopenic individuals, we deconvolved the bulk RNA-seq data with quanTIseq and visualized the estimated immune cell composition (**Supplementary Figure 6**). As in the intra-day study, CD4⁺ T cells, monocytes and M1 macrophages were estimated at a median fraction of 0 and excluded, and only the neutrophil, summed lymphoid and *Other* fractions were interpreted. Although composition varied substantially across the 14 patients, most showed a lower neutrophil fraction than the non-leukopenic mean and an expanded *Other* fraction (**Figure 5D**).

The quanTIseq estimates correlated with the matched blood counts (**Supplementary Figure 7**). The estimated neutrophil fraction correlated with the neutrophil share of the WBC count (Spearman ρ = 0.65, p = 2.0 × 10⁻⁸, n = 59), and the summed lymphoid fractions with the lymphocyte share (ρ = 0.79, p = 2.2 × 10⁻¹³, n = 58), although their absolute values were lower than the measured lymphocyte share, likely because CD4⁺ T cells were not resolved. In leukopenic samples, quanTIseq tended to underestimate the neutrophil fraction relative to the blood count, consistent with the larger unassigned fraction absorbing part of the signal. The *Other* fraction increased with decreasing WBC count (ρ = −0.38, p = 0.003) and decreasing hemoglobin (ρ = −0.32, p = 0.013); after mutual adjustment, its association with WBC count remained (partial ρ = −0.28, p = 0.029), whereas that with hemoglobin did not (partial ρ = −0.18, p = 0.17).

To characterize the *Other* fraction, we ranked all genes by their correlation with each sample’s *Other* fraction across all 60 samples and tested this ranking against the MSigDB Hallmark collection. Heme metabolism was the dominant signature by a wide margin (NES = 3.80, FDR = 2.0 × 10⁻⁶⁶), driven by the canonical erythroid/reticulocyte maturation program (including *SLC4A1*, *FECH*, *ANK1*, *SPTA1*, *AHSP*, *SLC25A37*, *KLF1*, *ALAS2* and *GATA1*), whereas the sets enriched in low-Other samples were dominated by immune programs (interferon-γ and interferon-α response, TNFα signaling via NF-κB, inflammatory response, allograft rejection and complement), with the pan-leukocyte marker PTPRC (CD45) in the leading edge of allograft rejection (**Supplementary Figure 8**). The *Other* fraction therefore predominantly reflects red-cell and reticulocyte transcripts, which the TIL10 reference used by quanTIseq, built for leukocyte subsets, does not model, consistent with the erythroid signature observed in the leukopenic-versus-non-leukopenic comparison (**Figure 5C**).

## Discussion

In this study, we present HemoPrint, an integrated workflow for cost-efficient whole-blood transcriptome profiling from 30-µL capillary blood microsamples, and evaluated it in different complementary settings: RNA stability during prolonged storage, the limit of quantification of the workflow, concordance between capillary and venous blood, intra-day variation in healthy volunteers, and a clinically defined leukopenic group. Together, the results show that a dried, volumetrically defined microsample supports transcriptome measurements that are reproducible and biologically interpretable, and they define the conditions under which this holds.

Previous studies have demonstrated the feasibility of combining decentralized blood collection with gene expression profiling. Finger-prick samples self-collected at home have been used for longitudinal monitoring of gene expression [20], a whole-transcriptome test based on 50 µL of capillary blood in a liquid preservative has been validated for shipment at ambient temperature [21], and the homeRNA kit, which couples capillary collection with immediate liquid stabilization [12], has enabled high-frequency profiling of an immune gene panel during respiratory infections [22]. Self-collected finger-prick blood has also been used to follow early immune responses in mild COVID-19 [23]. In parallel, DBS have been shown to yield transcriptomes that correlate with those from venous blood [50,51] and that can resolve the consequences of splicing variants in a diagnostic setting [52], and a targeted RNA-sequencing assay on stabilizer-treated VAMS tips has been described in abstract form [53]. HemoPrint builds on these developments by combining dried volumetric microsampling and on-tip RNA stabilization with globin mRNA blocking and early-pooling 3′ library preparation. Compared with liquid-based collection, the dried format avoids transferring freshly collected blood into a separate stabilization solution and yields a compact sample that is simple to store and ship. Compared with conventional DBS, the volumetric tip defines the sampled volume independently of hematocrit [16,17]. Globin blocking and early pooling in turn reduce the cost and labor of library preparation, which become limiting when many samples are analyzed.

### Storage conditions

Sample quality is a limiting factor for any decentralized sampling approach. Pre-analytical handling is a major source of variability in blood RNA measurements [10], and because degradation does not affect all transcripts equally, its influence on measured expression cannot be removed by library-size normalization alone [54]. Consistent with this, the main axis of variation in our storage experiment separated untreated microsamples stored above −20 °C from all others (**Figure 2B**), showing that suboptimal storage affects the transcriptome and not only the physical RNA integrity. Storage conditions should therefore be kept uniform, or at least recorded, within a study.

Pre-treating the VAMS tip with an RNA stabilizer is what makes storage outside a freezer possible. Without pre-treatment, RNA integrity was preserved only at −20 °C, and even frozen microsamples accumulated differentially expressed genes after three and four weeks. With pre-treatment, RNA integrity matched frozen storage for four weeks at 4 °C and for one week at 22 °C, and gene expression profiles remained essentially unchanged for four weeks at every temperature tested. After the first week at 22 °C, RQN declined at a similar rate with and without stabilizer, which suggests that the stabilizer acts mainly during collection and drying rather than by slowing later degradation; at 4 °C, it also appeared to slow degradation. The stabilizer itself did not alter the measured transcriptome, as pre-treated and untreated microsamples stored at −20 °C differed by at most one gene. For remote sampling, where a freezer may not be available, pre-treatment therefore provides a one-week ambient window for postal shipment without a cold chain, which extends to four weeks with refrigeration.

Two limitations apply. First, at 30 °C RNA integrity declined substantially even with pre-treatment. The gene expression profiles of these microsamples were nevertheless preserved, possibly because 3′ end sequencing requires only the 3′ end of each transcript to be intact, but shipment in warm conditions may still require insulated packaging or a shortened transit time, and temperatures above 30 °C were not tested. Second, our series extends to 28 days; because nucleic acids on dried matrices degrade progressively over longer periods [55], we recommend −20 °C for archiving rather than extrapolating ambient stability beyond the interval tested.

### The HemoPrint workflow and its analytical sensitivity

HemoPrint provides a high-throughput route from dried blood microsamples to 3′ RNA sequencing libraries. A key step of the PRISMAseq method is the blocking of abundant globin transcripts. Globin transcripts have been reported to account for 50 to 80% of reads in untreated whole-blood libraries [56], and reducing them increases the number of detectable genes [56,57]. PRISMAseq uses LNA-containing oligonucleotides against *HBB*, *HBA1* and *HBA2* to block these transcripts during reverse transcription. A related approach, in which globin-specific oligonucleotides are hybridized before cDNA synthesis with only a short additional incubation, reduced globin prevalence from about 63% to about 5% [58]. Our globin fraction of 9.4% is in line with the performance of comparable blocking approaches in human blood, where the hemoglobin fraction fell from 43% to 8.0% [56], and in 3′ sequencing of porcine blood, where globin reads fell from 56.4% to 10.1% [59].

The LOQ analysis shows what limits the precision of the workflow. Expressed in unique molecules, the LOQ was constant at ∼9 molecules per gene across a 16-fold range of sequencing depth. This is close to the limit set by counting statistics alone: for Poisson-distributed counts, the CV equals the inverse square root of the mean, so a CV of 30% is expected at approximately 11 molecules even in the absence of any technical noise. Precision for lowly expressed genes is therefore determined mainly by the number of molecules sampled rather than by variability introduced during extraction and library preparation, whose contribution is visible only as the CV floor of 5–8% for highly expressed genes. A practical consequence is that the quantifiable range can be extended simply by sequencing deeper: the number of genes above the LOQ rose from about 3600 per donor at 2 million reads to about 5300 at 16 million.

The 2 million-read depth used throughout this study is thus a compromise between cost and coverage. Reducing depth reduces the fraction of the transcriptome that is measurable [60]. At 2 million reads, about 3600 genes per donor were above the LOQ. This is suitable for monitoring signatures carried by moderately to highly expressed genes, whereas signatures that depend on low-abundance transcripts will require deeper sequencing.

### Capillary and venous blood transcriptomes

Most published blood transcriptomic signatures derive from venous blood, so the comparability of capillary material is a practical prerequisite. Within donors, capillary and venous profiles correlated closely (r^2^ = 0.83 to 0.96, median 0.95), close to the agreement between technical replicates, and separation in principal component space was driven by donor sex rather than blood source. Only 10 of 2532 tested genes (0.4%) were differentially expressed between blood sources after correcting for donor. This number was higher than in any of the label-swapped permutations, indicating a genuine but limited blood-source effect.

These values fall within the range reported by others. Microarray profiling of approximately 70 µL of finger-prick blood against matched venous samples gave r^2^ values of 0.88 to 0.96 [61], and capillary and venous whole-blood transcriptomes stabilized at collection were likewise reported to be highly concordant [21]. DBS transcriptomes correlated with matched stabilized whole blood at Spearman’s ρ = 0.887 to 0.941 [51], and genome-wide DBS profiles correlated at r = 0.85 with both whole blood and peripheral blood mononuclear cells while supporting the same biological conclusions [50]. Our results extend these observations to a volumetrically defined VAMS microsample processed through a pooled 3′ RNA-seq workflow.

The few genes that did differ point to a procedural rather than a biological explanation. Three of the four genes with an absolute log2 fold change above 1, all higher in venous samples, are immediate-early or stress-response transcripts (*FOS*, *DUSP1* and *G0S2*). The other venous-higher genes include further immediate-early and stress-response genes (*JUNB*, *SOCS3* and *CXCR4*). Induction of such genes in blood that is not stabilized immediately is well documented. Transcript levels change *ex vivo* in EDTA tubes unless the sample is stabilized at collection [9].

For instance, the expression of many genes in peripheral blood cells, including *JUN*, *FOS* and heat-shock genes, is highly sensitive to *ex vivo* incubation [62], and delays in blood processing produce extensive changes in the single-cell transcriptome [63]. Additionally, rapid *ex vivo* changes in EDTA blood have recently been characterized by RNA sequencing [64]. In our design, venous blood was first drawn into an EDTA tube and aliquoted before the pre-treated tips were loaded, whereas capillary blood was absorbed onto the tips directly from the finger. The venous-specific signature could therefore be explained by the longer interval between collection and stabilization. This interval was not recorded, however, and the delays studied in the literature are longer than those likely in our protocol, so the explanation remains a hypothesis that a time-controlled experiment could test. If confirmed, it would suggest that direct collection onto a pre-treated tip reduces a known source of handling-induced noise.

Not all studies agree. Stein et al. [65] reported 4940 genes differentially expressed between venous and capillary blood at baseline, together with divergent signatures after vaccination. Differences in collection systems, time to stabilization and analytical platform may contribute to this discrepancy. In our design, both blood sources were sampled onto the same device and processed in the same library, which isolates the effect of blood source from that of the workflow.

One limitation of our design is that with eight donors and a limited number of genes passing the expression filter at 2 million reads, the comparison is informative for moderately to highly expressed genes only, and subtle or low-abundance differences between the two blood sources cannot be excluded.

### Intra-day variation

Donor identity accounted for 70.8% of transcriptomic variance and sampling timepoint for 4.0%. Dominance of inter-individual variation is a well-described feature of whole-blood expression data, much of it attributable to differences in the relative proportions of blood cell subsets [66]. More recent work combining sequencing with flow cytometry found that neutrophil and lymphocyte counts are the primary determinants of whole-blood transcript levels for a large majority of expressed protein-coding genes [67]. The modest timepoint effect is in turn consistent with controlled laboratory studies in which fewer than 10% of blood transcripts showed a circadian expression profile [68,69]. This structure suggests that the most appropriate use of a platform of this kind is the within-person longitudinal design, in which each participant acts as his/her own control. Over longer timescales, however, the balance shifts: in 333 healthy individuals sampled three times over six months, most genes varied more within than between individuals, and the authors noted that such variation can inflate apparent inter-individual differences and limit reproducibility in cross-sectional designs [6]. Together, these observations suggest that an individual’s blood transcriptome is comparatively stable within a day but drifts over months, so a single sample captures only part of a person’s expression range, which further supports repeated within-person sampling.

Within the smaller timepoint component, gene set enrichment analysis identified more consistent changes than single-gene testing. Relative to waking, evening and post-breakfast samples showed enrichment of innate immune programs, and post-breakfast samples additionally showed enrichment of complement and platelet-related programs and lower expression of translation genes. In our own samples, these changes coincided with a shift in leukocyte composition: the estimated neutrophil fraction was higher after breakfast and in the evening in most donors, in line with the increase in leukocyte counts over the day reported in healthy young men [70], and in a sensitivity analysis adjusting for this fraction most of the innate immune, complement and platelet-related enrichments were no longer significant. Because ribosomal protein transcripts make up a larger share of the transcriptome in lymphocytes and reticulocytes than in neutrophils [67], a relative gain in neutrophils would also lower the translation signature. However, this adjustment cannot establish that the observed effects are driven by changes in cell composition, because neutrophil fractions were estimated from the same transcriptomic data and were themselves associated with timepoint. Distinguishing changes in cell abundance from changes in gene regulation within cells would require paired blood cell counts. The innate immune signals observed here should therefore be interpreted in the context of concurrent changes in neutrophil content rather than as independent transcriptional effects.

Heme metabolism behaved differently. It was the most strongly enriched gene set in the evening-versus-waking contrast and remained so after adjustment for the neutrophil fraction. A change in erythropoiesis is unlikely to explain a difference within a single day, because erythrocytes are produced in the bone marrow through a differentiation process that takes several days [71], and circulating erythrocytes, apart from young reticulocytes, no longer synthesize RNA, so that erythroid transcripts in blood mainly represent residual reticulocyte RNA [72]. Two independent readouts of this compartment, the globin share of reads and a score of non-globin erythroid genes, were both lower in the evening and correlated within donors, whereas the erythroid score did not track the estimated neutrophil fraction. We therefore interpret the heme metabolism signal as a lower contribution of reticulocyte RNA to the evening samples. This could arise from an overall increase in leukocyte RNA that a single estimated fraction does not capture, the same compositional effect discussed below for the leukopenia study, or from collection-related factors such as puncture depth, pressure applied to the finger or hemolysis. The diurnal variation in hemoglobin and erythrocyte counts reported in healthy young men [70] does not contradict this interpretation, as it may partly reflect shifts in plasma volume, for example with posture, which change hemoglobin concentration without altering red cell mass [73] and would affect all cell types in a sample alike. Our data cannot distinguish these explanations, and we do not interpret the signal as a change in erythroid biology.

The evening-versus-waking contrast should not, however, be read as a purely circadian effect. The waking sample was taken in the fasted state, whereas the evening sample followed a day of meals, activity and an exercise session, so time of day is confounded with cumulative behavior. We therefore interpret this contrast as the net within-day change under free-living conditions, which is the quantity that matters when deciding at what time participants in a decentralized study should sample.

The postprandial enrichment of innate immune programs (neutrophil degranulation and TNFα signaling via NF-κB at both time points, and inflammatory response at 3 h) and the higher estimated neutrophil fraction after breakfast are in line with reports that a high-fat or mixed meal increases neutrophil counts within 2-3 h [74] and raises activation markers on neutrophils and monocytes [75]. Meal-related changes in leukocyte gene expression over the day have also been described under controlled dietary conditions [5]. The postprandial contrasts additionally showed enrichment of complement, hemostasis and platelet activation at both time points, and of coagulation at 1.5 h, none of which was observed in the evening-versus-waking contrast. Postprandial lipemia has been associated with platelet activation and increased platelet–monocyte aggregates [76], but in our data these enrichments were also largely lost after adjustment for the neutrophil fraction, so they may partly reflect neutrophil-expressed genes within these gene sets rather than platelet activity.

In contrast to the evening-versus-waking and postprandial contrasts, no individual gene or gene set reached FDR < 0.05 in the comparison of post-exercise with pre-exercise samples. The most likely explanation is the design of the perturbation: participants chose their own activity, and its modality, duration and intensity were neither standardized nor recorded. The transcriptional response of leukocytes to acute exercise depends on duration and intensity [77], and studies that detect substantial responses have generally imposed a controlled workload, such as 30 min of cycling at approximately 80% of peak oxygen uptake [78] or a symptom-limited exercise test [79]. Where the stimulus differs between participants, a paired contrast that assumes a shared effect has limited power, since the heterogeneity contributes to within-donor dispersion.

These considerations are relevant to decentralized study design more generally: self-collection makes frequent sampling straightforward but does not standardize the stimulus. Studies of self-reported perturbations would benefit from either a verified protocol or structured recording of the relevant covariates so that heterogeneity can be modeled, and longitudinal studies should fix the time of sampling, for example on waking and before breakfast, to avoid adding within-day variation to the signal of interest.

### Leukopenia study

The leukopenia study was included as a positive control, since the expected direction of the result is known from an independent clinical measurement. Leukopenic and non-leukopenic samples did not differ in age, sex or RNA concentration, although most leukopenic patients were also anemic (9 of 14 versus 1 of 46). The two groups separated along the first principal component of an unsupervised analysis (31.4% of variance, p = 0.0004), and 964 of 4780 tested genes (20.2%) were differentially expressed at FDR < 0.05, of which 341 were lower and 623 higher in leukopenic samples.

A coordinated, transcriptome-wide shift is what the dependence of whole-blood expression on the leukocyte differential would predict [66,67]. In this cohort, leukopenia reflected a reduction in both neutrophils and lymphocytes (**Table 1**), so the shift is expected to involve both compartments. The most significantly downregulated genes are consistent with this interpretation. *CXCR2*, the strongest signal, is largely neutrophil-restricted and forms part of the chemokine axis regulating neutrophil release from the bone marrow, acting antagonistically to CXCR4-mediated retention [80,81]. *CXCR4* was also among the ten most significantly downregulated genes, and gain-of-function *CXCR4* variants cause chronic neutropenia in WHIM syndrome [82], which supports the relevance of this axis to circulating neutrophil number. The list also contains the pan-leukocyte marker *PTPRC* (CD45), and the remaining genes (*TXNIP*, *ZFP36L2*, *LITAF*, *TGFBR2*, *SORL1*, *CPPED1* and *FAM174A*) are likewise leukocyte-expressed.

The pathway-level and deconvolution analyses both point in the same direction. Neutrophil signatures from the ImmuneSigDB collection, which were defined in independent experiments on purified cell types and not from leukocyte counts [49], placed neutrophil-high genes in the non-leukopenic group, and of the three Hallmark sets enriched in non-leukopenic samples, TNFα signaling via NF-κB was driven by immediate-early and myeloid activation genes. Conversely, the sets enriched in leukopenic samples were dominated by heme metabolism and oxidative phosphorylation, with a leading edge of canonical erythroid genes. Because sequencing counts are compositional, a contraction of the leukocyte compartment raises the relative share of erythroid transcripts even when reticulocyte output is unchanged, so part of the signal among the 623 genes that were higher in leukopenic samples may reflect altered composition rather than induction. The cellular deconvolution analysis supports this reading as most leukopenic samples showed a reduced neutrophil fraction and an expanded unassigned fraction, and this fraction tracked an erythroid program while being inversely associated with leukocyte immune programs. The concurrent anemia in most leukopenic patients complicates this reading. Erythroid transcripts in whole blood derive largely from reticulocytes, so the heme metabolism signal could also reflect increased erythropoiesis in response to anemia. Conversely, most leukopenic patients had cytopenias in more than one lineage, a pattern that, as in bone marrow failure, is typically accompanied by low reticulocyte counts [83], making a compensatory reticulocyte response less likely in these patients. In our data, the unassigned fraction tracked the WBC count more closely than hemoglobin, which favors altered composition as the main driver, although without reticulocyte counts the two contributions cannot be fully separated. As described in the intra-day study, this again exposes a limitation of applying a signature matrix designed for tumor-infiltrating leukocytes [44] to whole blood: erythroid transcripts have no reference profile and are absorbed into the unassigned fraction, and CD4⁺ T cells and monocytes, the main lymphoid and mononuclear myeloid populations of blood, were not resolved. Although the quanTIseq estimates tracked the measured neutrophil and lymphocyte proportions, references built for blood that support absolute deconvolution [84], ideally extended with erythroid profiles and calibrated against matched blood counts, would allow composition and per-cell expression to be separated.

The potential clinical applications of such measurements are nevertheless clear. Efforts to perform RNA sequencing from low-input blood samples of patients with febrile neutropenia highlight the interest in capturing clinically relevant immunological information in this condition [85]. Furthermore, whole-blood transcriptomic signatures have been identified for respiratory viral infections [1], tuberculosis [86], sepsis endotypes [87], and a broader range of inflammatory and infectious conditions [2]. Microsampling has been proposed as a collection route for decentralized clinical studies [88,89], and platforms of this kind may help to make such signatures accessible outside the clinic [11,12,19]. The leukopenia samples were, however, prepared from venous EDTA blood rather than from self-collected capillary blood, so this experiment validates the analytical workflow in a clinical sample set but not yet the full decentralized use case.

### Limitations and outlook

Beyond the limitations specific to each experiment, some apply to the study as a whole. The cohorts were small, and the healthy-volunteer studies consisted of young adults, so the variance estimates reported here may not generalize to older or clinical populations. Capillary collection was either supervised (capillary-versus-venous study) or performed by participants who returned their samples within 24 h (intra-day study); usability and sample quality in unsupervised home collection with postal return remain to be tested. As a 3′ RNA-seq method run at modest depth, HemoPrint quantifies gene-level expression of moderately to highly expressed genes and does not provide information on isoforms or sequence variants. Addressing these points, pairing microsamples with blood counts to enable blood-specific deconvolution, and applying the platform to within-person time series in clinical settings are the natural next steps.

## Conclusion

In summary, HemoPrint combines volumetric 30 µL capillary microsampling, on-tip RNA stabilization, globin mRNA blocking during reverse transcription, and early-pooled 3′ library construction into a workflow suitable for frequent whole-blood transcriptome measurement outside a laboratory. Pre-treated microsamples tolerate one week at room temperature and four weeks under refrigeration, quantification is limited mainly by molecule-counting statistics, and capillary profiles agree closely with matched venous blood. The data resolve within-day and postprandial variation whose direction is consistent with known blood cell rhythms, and they distinguish a clinically defined leukopenic group. These properties make HemoPrint a promising basis for scalable, and self-collected longitudinal transcriptomic studies.

## Declarations

### Author’s contributions

**Elena Ramos Varas**: Writing – original draft, Formal Analysis, Visualization, Data curation, Conceptualization, Investigation. **Amber Van Daele**: Methodology. **Hanne Van Droogenbroeck**: Methodology. **Koen Kas**: Writing – review & editing, Funding acquisition. **Stijn Lambrecht**: Resources, Data curation, Writing – review & editing. **Pieter Mestdagh**: Conceptualization, Writing –review & editing, Supervision, Funding acquisition, Project administration. **Jo Vandesompele**: Conceptualization, Writing – review & editing, Supervision, Funding acquisition, Project administration.

## Data Availability

All data produced in the present study are available upon reasonable request to the authors

## Acknowledgments

The computational resources (Stevin Supercomputer Infrastructure) and services used in this work were provided by the VSC (Flemish Supercomputer Center), funded by Ghent University, FWO and the Flemish Government.

