## Supplementary material for "HemoPrint: a method for immune system monitoring from a small volume of capillary blood": HemoPrint_SupplementaryMaterial_v2.docx

### Supplementary Figures

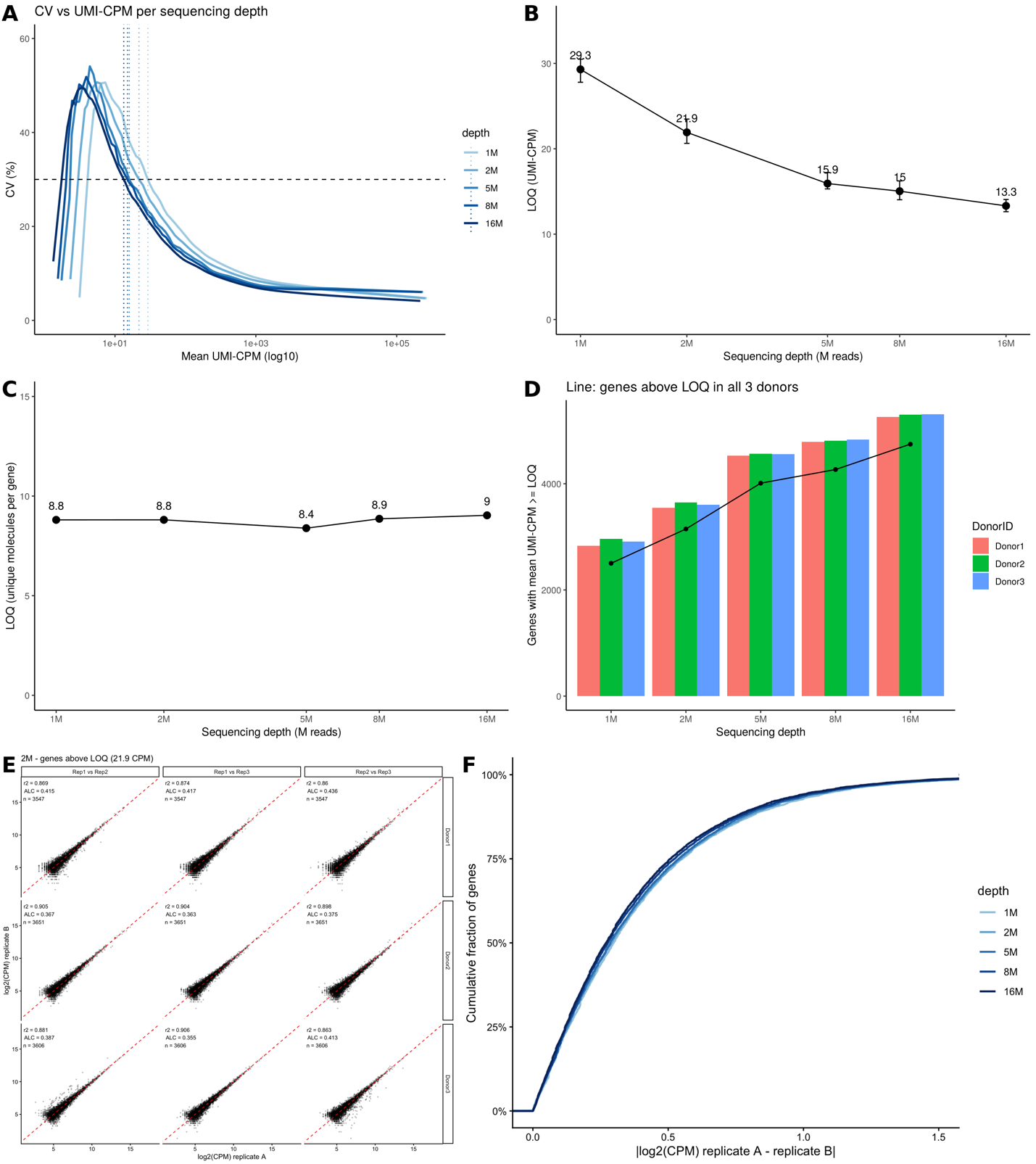

**Supplementary Figure 1.** Limit of quantification (LOQ) of HemoPrint. Nine libraries (3 donors × 3 full-workflow technical replicates) were downsampled to 1, 2, 5, 8 and 16 million reads. (A) LOWESS fits of the coefficient of variation (CV) between technical replicates against mean UMI-CPM at each depth; dashed line, CV = 30%; dotted lines, LOQ at each depth. (B) LOQ in UMI-CPM against sequencing depth. (C) LOQ expressed as unique molecules per gene. (D) Number of genes with a mean UMI-CPM at or above the LOQ per donor at each depth; the line shows the genes above the LOQ in all three donors. (E) log2 CPM of pairs of technical replicates at 2 million reads for the genes above the LOQ, with r², ALC and the number of genes for each pair; red dashed line, identity. (F) Cumulative distribution of the absolute log2 CPM difference between technical replicates at each depth.

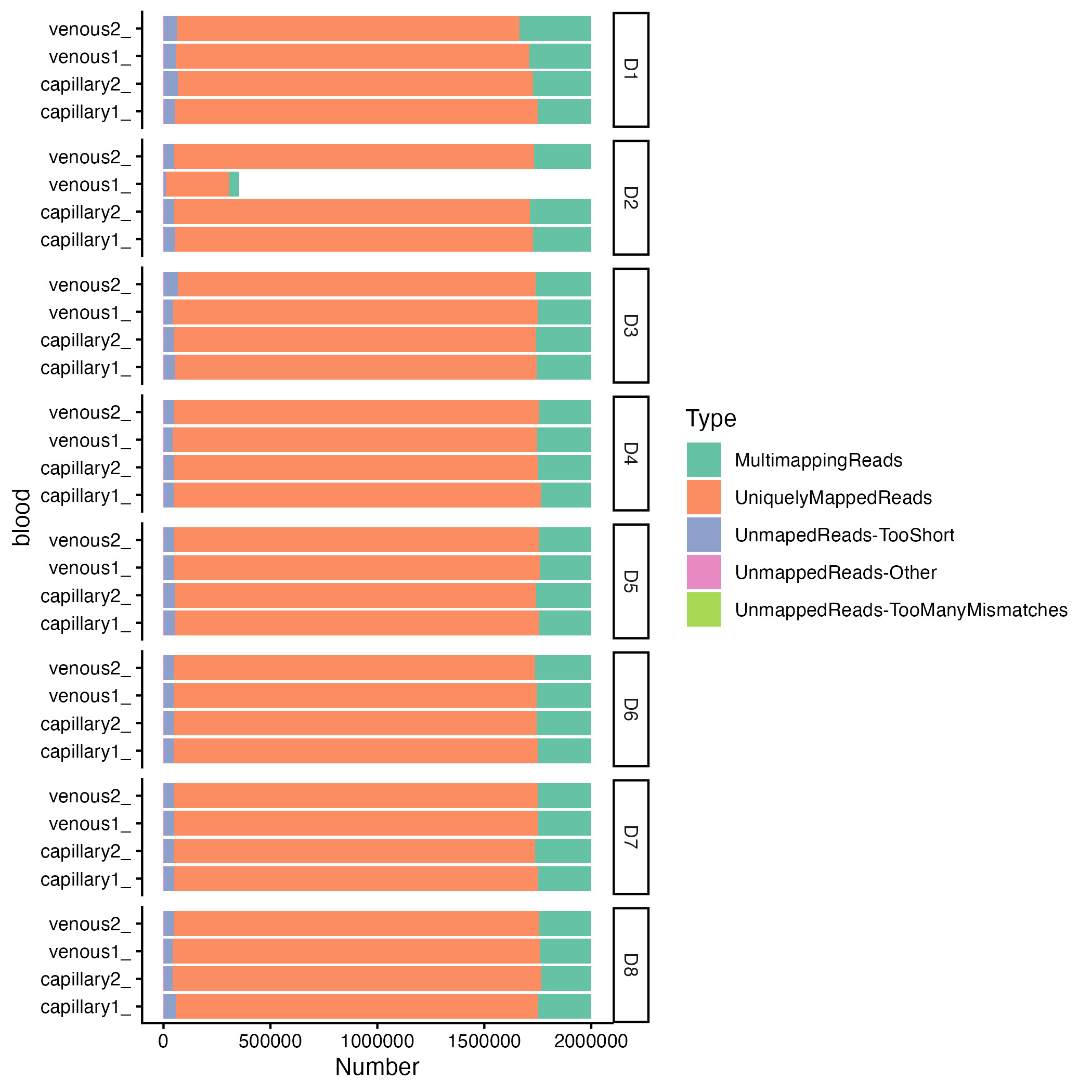

**Supplementary Figure 2.** Read mapping of capillary and venous microsamples after downsampling to 2 million reads, by donor (D1–D8) and replicate. Venous replicate 1 of Donor 2 yielded fewer than 300,000 uniquely mapped reads and was excluded from all analyses.

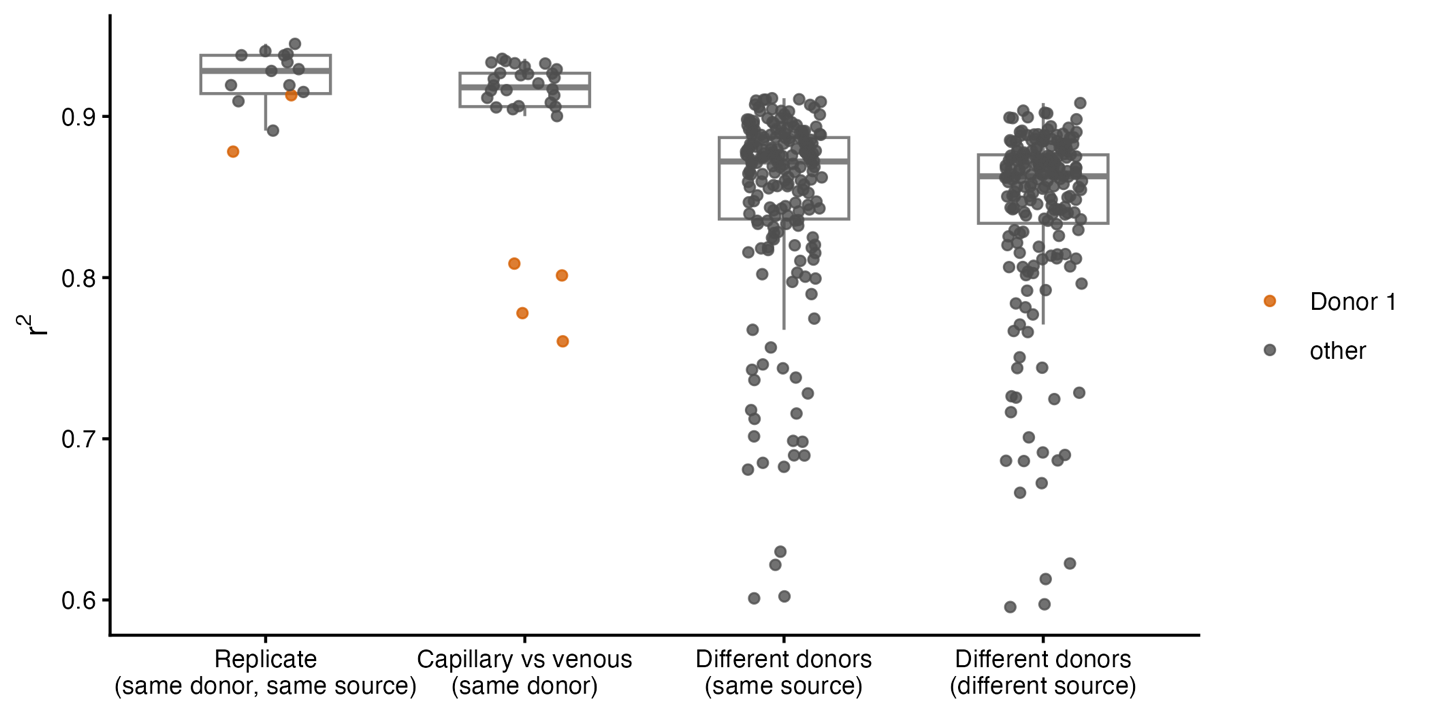

**Supplementary Figure 3.** r² between individual microsamples at three levels: technical replicates (same donor and blood source), capillary versus venous microsamples of the same donor, and microsamples of different donors, from the same or a different blood source. Pairs from Donor 1 are shown in orange.

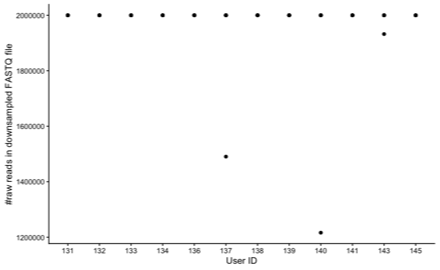

**Supplementary Figure 4.** Number of reads in FASTQ files after downsampling to 2,000,000 reads.

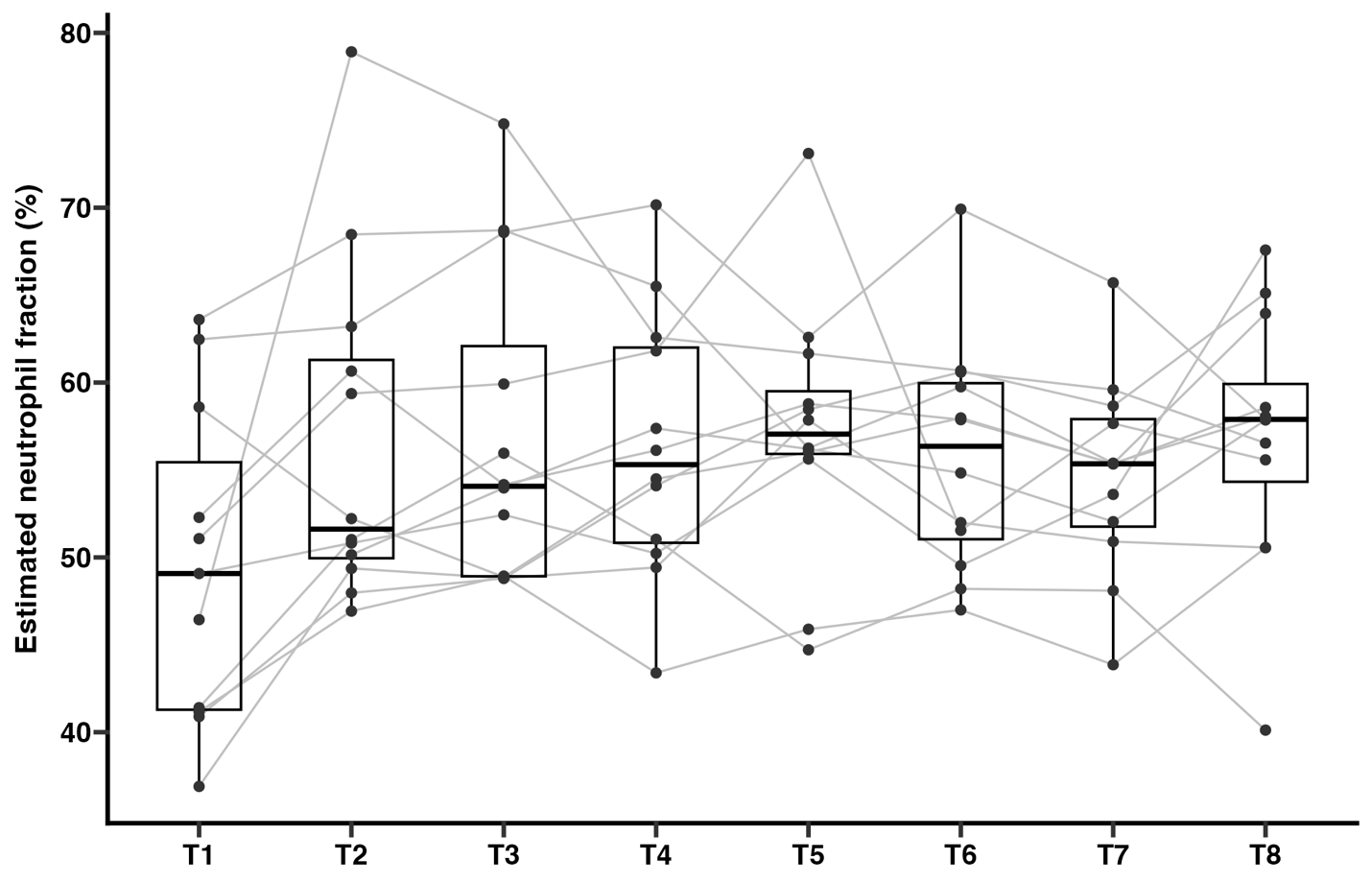

**Supplementary Figure 5.** Estimated neutrophil fraction across the intra-day timepoints. Neutrophil fractions were estimated with quanTIseq (TIL10 signature) in each of the 95 microsamples. Grey lines connect samples from the same donor; boxes show the median and interquartile range at each timepoint, with whiskers extending to 1.5 × the interquartile range. T1, right after waking up; T2, 1.5 h after breakfast; T3, 3 h after breakfast; T4, 1.5 h after lunch; T5, 3 h after lunch; T6, right before sports; T7, 15 min after sports; T8, evening before going to sleep. Estimates for other cell types are provided in Supplementary Table S14 but were not interpreted, as the tumor-derived signature does not resolve all circulating cell populations in whole blood.

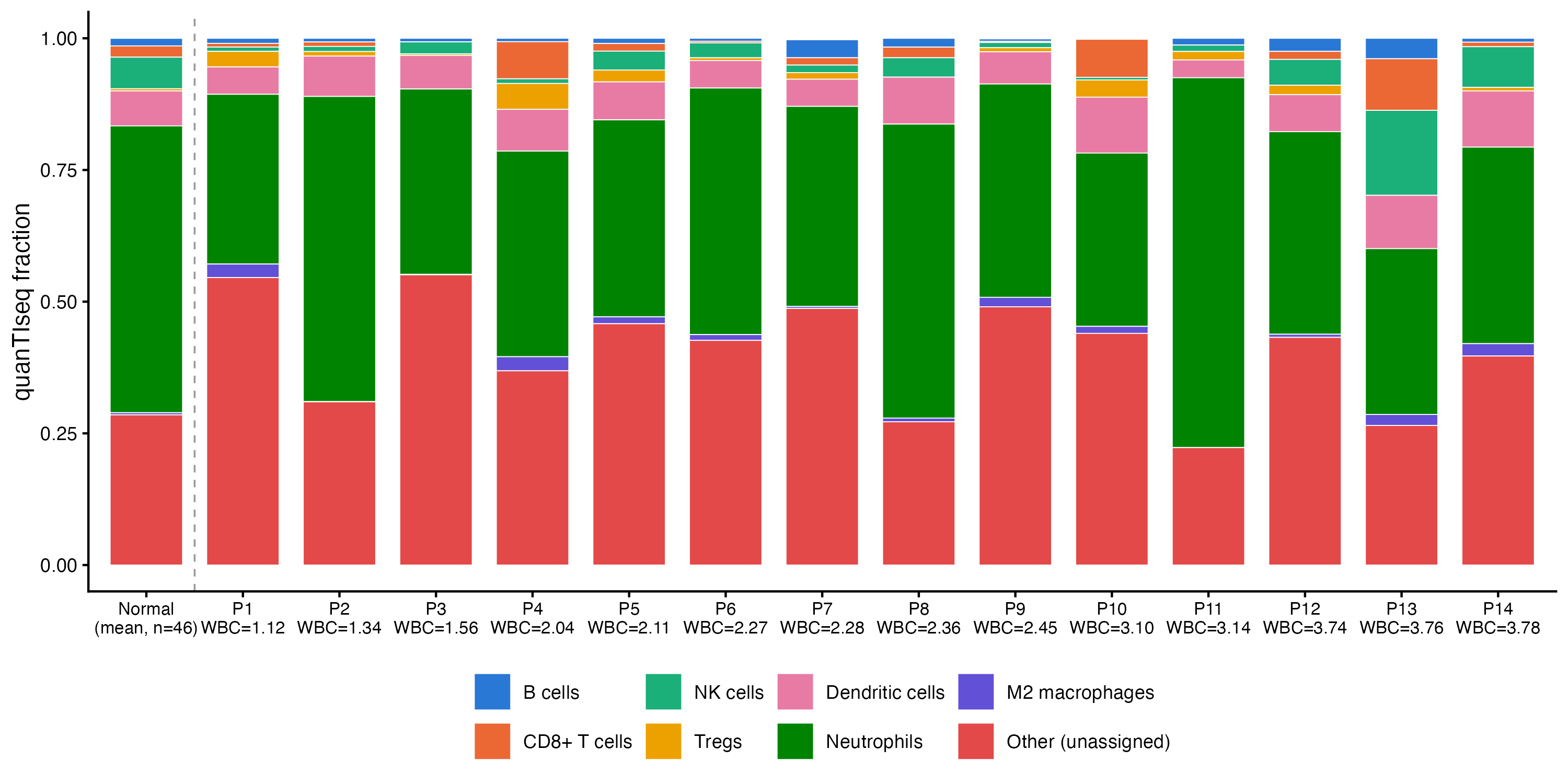

**Supplementary Figure 6.** quanTIseq composition of individual leukopenic samples (n = 14), ordered by white blood cell (WBC) count, compared with the mean composition of the 46 non-leukopenic samples.

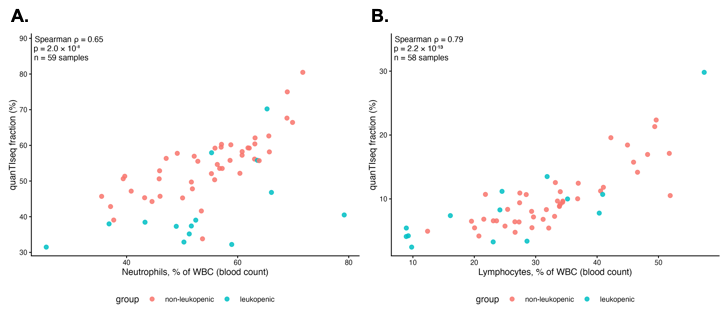

**Supplementary Figure 7.** Agreement between quanTIseq estimates and the matched blood counts in the leukopenia dataset. (A) Neutrophil fraction estimated by quanTIseq versus neutrophils as a percentage of the WBC count. (B) Summed B-cell, NK-cell, CD8⁺ T-cell, and Treg fractions versus lymphocytes as a percentage of the WBC count. Points are colored by group (non-leukopenic, n = 46; leukopenic, n = 14); one and two samples without a differential count are omitted from A and B, respectively. Spearman correlations are computed over all plotted samples.

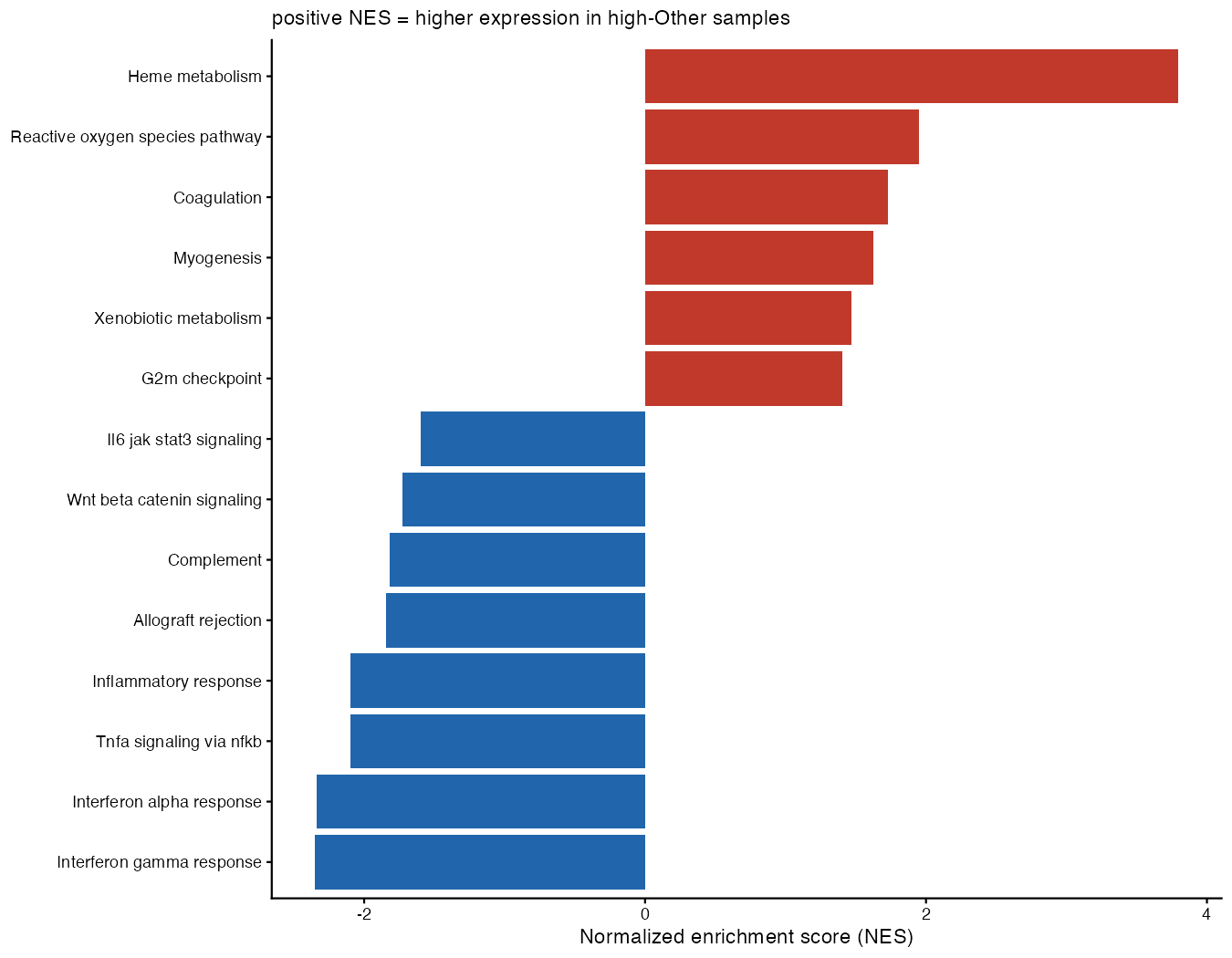

**Supplementary Figure 8.** Hallmark gene sets associated with the quanTIseq “Other” fraction. Genes were ranked by their Spearman correlation with each sample’s Other fraction across all 60 samples and tested against the MSigDB Hallmark collection by pre-ranked GSEA. Bars show normalized enrichment scores (NES) for the 14 of 50 tested Hallmark gene sets significant at FDR<0.05; positive values (red) indicate higher expression in high-Other samples, negative values (blue) indicate higher expression in low-Other samples.

### Supplementary Tables

**Table S1.** Gene expression after storage, compared with frozen storage. Each storage condition is compared with microsamples of the same pre-treatment group stored for 7 days at −20 °C (DESeq2 Wald test; 11356 genes tested). n, number of microsamples in the condition. r, mean Pearson correlation coefficient over all sample pairs between the condition and the reference (variance-stabilized counts). DEGs, number of differentially expressed genes at FDR < 0.05. Mean correlation between replicates stored at −20 °C: 0.906 (range 0.889–0.922) with pre-treatment and 0.856 (range 0.804–0.895) without.

| Pre-treatment | Temperature (°C) | Storage (days) | n | r | DEGs |
| --- | --- | --- | --- | --- | --- |
| pre-treated | −20 | 14 | 3 | 0.913 | 0 |
| pre-treated | −20 | 21 | 3 | 0.904 | 0 |
| pre-treated | −20 | 28 | 3 | 0.905 | 0 |
| pre-treated | 4 | 7 | 3 | 0.909 | 0 |
| pre-treated | 4 | 14 | 3 | 0.922 | 0 |
| pre-treated | 4 | 21 | 2 | 0.903 | 0 |
| pre-treated | 4 | 28 | 3 | 0.839 | 1 |
| pre-treated | 22 | 7 | 3 | 0.891 | 0 |
| pre-treated | 22 | 14 | 3 | 0.911 | 0 |
| pre-treated | 22 | 21 | 3 | 0.901 | 0 |
| pre-treated | 22 | 28 | 3 | 0.909 | 0 |
| pre-treated | 30 | 7 | 3 | 0.903 | 0 |
| pre-treated | 30 | 14 | 3 | 0.907 | 0 |
| pre-treated | 30 | 21 | 3 | 0.911 | 0 |
| pre-treated | 30 | 28 | 3 | 0.911 | 0 |
| untreated | −20 | 14 | 3 | 0.873 | 1 |
| untreated | −20 | 21 | 3 | 0.853 | 12 |
| untreated | −20 | 28 | 3 | 0.828 | 35 |
| untreated | 4 | 7 | 3 | 0.789 | 28 |
| untreated | 4 | 14 | 3 | 0.85 | 34 |
| untreated | 4 | 21 | 3 | 0.81 | 31 |
| untreated | 4 | 28 | 3 | 0.851 | 51 |
| untreated | 22 | 7 | 3 | 0.798 | 21 |
| untreated | 22 | 14 | 3 | 0.875 | 36 |
| untreated | 22 | 21 | 3 | 0.851 | 27 |
| untreated | 22 | 28 | 3 | 0.859 | 42 |
| untreated | 30 | 7 | 3 | 0.81 | 79 |
| untreated | 30 | 14 | 3 | 0.855 | 85 |
| untreated | 30 | 21 | 3 | 0.851 | 48 |
| untreated | 30 | 28 | 3 | 0.816 | 95 |

**Table S2.** Gene expression in pre-treated compared with untreated microsamples. Pre-treated and untreated microsamples are compared within each storage temperature and duration (DESeq2 Wald test; 11,356 genes tested). r, mean Pearson correlation coefficient over all pre-treated–untreated sample pairs (variance-stabilized counts). DEGs, number of differentially expressed genes at FDR < 0.05, with the number higher in each group. n = 3 microsamples per group, except pre-treated at 4 °C for 21 days (n = 2).

| Temperature (°C) | Storage (days) | r | DEGs | Higher in pre-treated | Higher in untreated |
| --- | --- | --- | --- | --- | --- |
| −20 | 7 | 0.887 | 1 | 0 | 1 |
| −20 | 14 | 0.896 | 0 | 0 | 0 |
| −20 | 21 | 0.874 | 1 | 0 | 1 |
| −20 | 28 | 0.854 | 0 | 0 | 0 |
| 4 | 7 | 0.802 | 43 | 5 | 38 |
| 4 | 14 | 0.878 | 61 | 12 | 49 |
| 4 | 21 | 0.823 | 30 | 2 | 28 |
| 4 | 28 | 0.812 | 24 | 8 | 16 |
| 22 | 7 | 0.799 | 27 | 6 | 21 |
| 22 | 14 | 0.898 | 39 | 11 | 28 |
| 22 | 21 | 0.867 | 24 | 4 | 20 |
| 22 | 28 | 0.88 | 32 | 4 | 28 |
| 30 | 7 | 0.813 | 114 | 44 | 70 |
| 30 | 14 | 0.865 | 102 | 34 | 68 |
| 30 | 21 | 0.869 | 68 | 15 | 53 |
| 30 | 28 | 0.839 | 81 | 25 | 56 |

**Table S3.** RNA yield and input of samples used in the comparison of venous vs capillary transcriptomes.

| DonorID | BloodSource | [RNA] (ng/µL) | Input library prep (ng) |
| --- | --- | --- | --- |
| Donor1 | Capillary | 9.8 | 76.44 |
| Donor1 | Capillary | 18.1 | 99.912 |
| Donor1 | Venous | 3.8 | 29.64 |
| Donor1 | Venous | 19.8 | 99.99 |
| Donor2 | Capillary | 7 | 54.6 |
| Donor2 | Capillary | 14.8 | 100.048 |
| Donor2 | Venous | 1.7 | 13.26 |
| Donor2 | Venous | 15.5 | 99.975 |
| Donor3 | Capillary | 7.6 | 59.28 |
| Donor3 | Capillary | 14.4 | 99.936 |
| Donor3 | Venous | 22.9 | 100.073 |
| Donor3 | Venous | 18.3 | 99.918 |
| Donor4 | Capillary | 8.2 | 63.96 |
| Donor4 | Capillary | 23.2 | 99.992 |
| Donor4 | Venous | 21 | 99.96 |
| Donor4 | Venous | 13.9 | 99.941 |
| Donor5 | Capillary | 4.6 | 35.88 |
| Donor5 | Capillary | 14.3 | 99.957 |
| Donor5 | Venous | 25.5 | 99.96 |
| Donor5 | Venous | 19.7 | 100.076 |
| Donor6 | Capillary | 3.9 | 30.42 |
| Donor6 | Capillary | 13.6 | 99.96 |
| Donor6 | Venous | 18.8 | 100.016 |
| Donor6 | Venous | 17.1 | 100.035 |
| Donor7 | Capillary | 7.9 | 61.62 |
| Donor7 | Capillary | 13.4 | 103.984 |
| Donor7 | Venous | 16.3 | 99.919 |
| Donor7 | Venous | 14 | 99.96 |
| Donor8 | Capillary | 4.8 | 37.44 |
| Donor8 | Capillary | 16 | 100 |
| Donor8 | Venous | 20.6 | 99.91 |
| Donor8 | Venous | 23 | 100.05 |

**Table S4. Permutational multivariate analysis of variance (PERMANOVA) of the intra-day dataset.** Euclidean distances on variance-stabilised counts of the 500 most variable genes, 95 samples, 999 permutations. Model 1 uses marginal (type III) sums of squares and free permutations; model 2 tests timepoint alone with permutations restricted within donor.

| **Model** | **Term** | **Df** | **Sum of squares** | **R^2^** | **Pseudo-F** | **P** |
| --- | --- | --- | --- | --- | --- | --- |
| 1. ~ donor + timepoint (marginal) | donor | 11 | 5621.0 | 0.70809 | 19.5575 | 0.001 *** |
|  | timepoint | 7 | 319.8 | 0.04029 | 1.7486 | 0.003 ** |
|  | Residual | 76 | 1985.7 | 0.25015 |  |  |
|  | Total | 94 | 7938.3 | 1.00000 |  |  |
| 2. ~ timepoint (permuted within donor) | timepoint | 7 | 331.6 | 0.04177 | 0.5418 | 0.001 *** |
|  | Residual | 87 | 7606.7 | 0.95823 |  |  |
|  | Total | 94 | 7938.3 | 1.00000 |  |  |

**Table S5.** Results differential gene expression breakfast 1.5h vs waking up.

| ensembl | symbol | baseMean | log2FoldChange | lfcSE | pvalue | padj |
| --- | --- | --- | --- | --- | --- | --- |
| ENSG00000227507 | LTB | 1199.215225 | -0.210585489 | 0.065406659 | 0.000103436 | 0.034030478 |
| ENSG00000198876 | DCAF12 | 271.6230198 | 0.390495195 | 0.158797909 | 0.000374782 | 0.041101132 |
| ENSG00000277734 | TRAC | 211.364172 | -0.287184631 | 0.105427068 | 0.000330758 | 0.041101132 |
| ENSG00000116741 | RGS2 | 860.8798552 | 0.254273434 | 0.099438542 | 0.000527867 | 0.043417101 |

**Table S6.** Results differential gene expression breakfast 3h vs waking up.

| ensembl | symbol | baseMean | log2FoldChange | lfcSE | pvalue | padj |
| --- | --- | --- | --- | --- | --- | --- |
| ENSG00000116741 | RGS2 | 860.879855 | 0.41093781 | 0.09398279 | 6.22E-07 | 0.0013033 |
| ENSG00000113719 | ERGIC1 | 94.7122319 | 0.41011963 | 0.09454781 | 8.08E-07 | 0.0013033 |
| ENSG00000187116 | LILRA5 | 58.7675412 | 0.55025352 | 0.12914958 | 1.20E-06 | 0.0013033 |
| ENSG00000075426 | FOSL2 | 151.635304 | 0.38563361 | 0.09971253 | 6.29E-06 | 0.00462164 |
| ENSG00000168685 | IL7R | 47.7838005 | -0.4888143 | 0.12977947 | 7.07E-06 | 0.00462164 |
| ENSG00000198160 | MIER1 | 24.080375 | -0.9463218 | 0.29437031 | 3.48E-05 | 0.01897151 |
| ENSG00000166523 | CLEC4E | 26.3901717 | 0.5746608 | 0.17992682 | 5.27E-05 | 0.0246074 |
| ENSG00000179144 | GIMAP7 | 92.991252 | -0.3394534 | 0.10729234 | 7.87E-05 | 0.03213165 |
| ENSG00000084093 | REST | 9.57689547 | -0.8487114 | 0.28713434 | 9.96E-05 | 0.03451599 |
| ENSG00000112303 | VNN2 | 528.72737 | 0.33139837 | 0.10692797 | 0.00010565 | 0.03451599 |

**Table S7.** Results differential gene expression from the circadian contrast.

| ensembl | symbol | baseMean | log2FoldChange | lfcSE | pvalue | padj |
| --- | --- | --- | --- | --- | --- | --- |
| ENSG00000179820 | MYADM | 171.531019 | 0.60388132 | 0.09673286 | 1.95E-11 | 4.76E-08 |
| ENSG00000115523 | GNLY | 44.4398802 | -0.6543932 | 0.17429455 | 6.76E-06 | 0.00412491 |
| ENSG00000113368 | LMNB1 | 72.2301814 | 0.56279499 | 0.14567761 | 4.79E-06 | 0.00412491 |
| ENSG00000204131 | NHSL2 | 23.1260261 | 0.69239314 | 0.17890027 | 5.59E-06 | 0.00412491 |
| ENSG00000112303 | VNN2 | 528.72737 | 0.37702548 | 0.10510949 | 1.79E-05 | 0.00483955 |
| ENSG00000133606 | MKRN1 | 598.012586 | -0.3158636 | 0.08451451 | 1.52E-05 | 0.00483955 |
| ENSG00000147454 | SLC25A37 | 3352.63219 | -0.3620674 | 0.09776293 | 1.45E-05 | 0.00483955 |
| ENSG00000107262 | BAG1 | 454.298284 | -0.4100052 | 0.11364504 | 1.61E-05 | 0.00483955 |
| ENSG00000022840 | RNF10 | 359.253452 | -0.3389769 | 0.09163197 | 1.40E-05 | 0.00483955 |
| ENSG00000116741 | RGS2 | 860.879855 | 0.33000917 | 0.09540717 | 3.14E-05 | 0.0076647 |
| ENSG00000160888 | IER2 | 109.036877 | 0.31749299 | 0.09641578 | 4.21E-05 | 0.0085523 |
| ENSG00000100225 | FBXO7 | 288.45512 | -0.3135456 | 0.09347989 | 4.04E-05 | 0.0085523 |
| ENSG00000138867 | GUCD1 | 85.8278471 | -0.3722329 | 0.11119093 | 4.59E-05 | 0.00861182 |
| ENSG00000150867 | PIP4K2A | 259.320414 | -0.3198673 | 0.09437155 | 4.99E-05 | 0.00869525 |
| ENSG00000155744 | HYCC2 | 82.3814118 | 0.46442553 | 0.15583139 | 0.00011807 | 0.01800618 |
| ENSG00000013306 | SLC25A39 | 184.196333 | -0.333039 | 0.10789707 | 0.00011251 | 0.01800618 |
| ENSG00000188895 | MSL1 | 75.1544313 | 0.34676719 | 0.11571994 | 0.0001688 | 0.02422742 |
| ENSG00000100568 | VTI1B | 110.97633 | -0.2628044 | 0.087151 | 0.00019059 | 0.02583564 |
| ENSG00000154122 | ANKH | 21.878472 | -0.4844981 | 0.17259157 | 0.00020969 | 0.0269288 |
| ENSG00000004939 | SLC4A1 | 1240.10273 | -0.3127884 | 0.10753493 | 0.00024682 | 0.03011173 |
| ENSG00000163220 | S100A9 | 1728.30922 | 0.25664044 | 0.09254453 | 0.0002778 | 0.03227729 |
| ENSG00000065978 | YBX1 | 916.613173 | -0.3089357 | 0.11402429 | 0.0003975 | 0.03370315 |
| ENSG00000117560 | FASLG | 21.0399192 | -0.5419813 | 0.21346279 | 0.00040832 | 0.03370315 |
| ENSG00000124831 | LRRFIP1 | 104.06617 | 0.30477575 | 0.11279437 | 0.00040501 | 0.03370315 |
| ENSG00000073792 | IGF2BP2 | 12.3257715 | -0.6103369 | 0.23271161 | 0.00033295 | 0.03370315 |
| ENSG00000164047 | CAMP | 14.9464604 | 0.60084417 | 0.22970393 | 0.00036676 | 0.03370315 |
| ENSG00000145335 | SNCA | 553.481637 | -0.3383994 | 0.1273672 | 0.00041438 | 0.03370315 |
| ENSG00000244734 | HBB | 122948.567 | -0.2808008 | 0.10244187 | 0.0003963 | 0.03370315 |
| ENSG00000182512 | GLRX5 | 132.445183 | -0.3990327 | 0.14832109 | 0.00032008 | 0.03370315 |
| ENSG00000198336 | MYL4 | 29.0109081 | -0.4223907 | 0.16074946 | 0.00037258 | 0.03370315 |
| ENSG00000167552 | TUBA1A | 173.205645 | 0.28001988 | 0.10671455 | 0.00044853 | 0.03530399 |
| ENSG00000198160 | MIER1 | 24.080375 | -0.7096375 | 0.3100037 | 0.00054194 | 0.03778098 |
| ENSG00000162722 | TRIM58 | 77.7575202 | -0.3343058 | 0.13108242 | 0.00054126 | 0.03778098 |
| ENSG00000136938 | ANP32B | 239.775259 | -0.2896046 | 0.11090863 | 0.00053988 | 0.03778098 |
| ENSG00000123329 | ARHGAP9 | 77.6423544 | 0.28839338 | 0.10861702 | 0.00052088 | 0.03778098 |
| ENSG00000060237 | WNK1 | 58.8838401 | -0.4256139 | 0.17401128 | 0.00058062 | 0.03935301 |
| ENSG00000143401 | ANP32E | 30.6300599 | -0.579885 | 0.25932323 | 0.00066884 | 0.04290269 |
| ENSG00000115828 | QPCT | 14.0183405 | 0.61520126 | 0.26512761 | 0.00075607 | 0.04290269 |
| ENSG00000153574 | RPIA | 185.436383 | -0.322339 | 0.131227 | 0.00071149 | 0.04290269 |
| ENSG00000188186 | LAMTOR4 | 262.427002 | 0.18968175 | 0.06804028 | 0.00068696 | 0.04290269 |
| ENSG00000149212 | SESN3 | 39.1092904 | -0.3619357 | 0.14812046 | 0.00066008 | 0.04290269 |
| ENSG00000066926 | FECH | 50.4737395 | -0.3752177 | 0.15774349 | 0.00075581 | 0.04290269 |
| ENSG00000167670 | CHAF1A | 36.3486333 | -0.3799391 | 0.15773474 | 0.00074143 | 0.04290269 |
| ENSG00000136842 | TMOD1 | 21.5517564 | -0.4204039 | 0.17943592 | 0.00078653 | 0.04361676 |
| ENSG00000170315 | UBB | 863.965681 | -0.3413719 | 0.1435302 | 0.00082961 | 0.04379914 |
| ENSG00000124098 | FAM210B | 131.792346 | -0.2754249 | 0.11149355 | 0.00084007 | 0.04379914 |
| ENSG00000210194 | NA | 286.896884 | -0.2512724 | 0.09929094 | 0.00084367 | 0.04379914 |
| ENSG00000165406 | MARCHF8 | 106.395719 | -0.2753006 | 0.10746663 | 0.00092448 | 0.04699428 |
| ENSG00000079308 | TNS1 | 49.5709597 | -0.3032764 | 0.13153591 | 0.00096568 | 0.0480867 |

**Supplementary Tables S8–S13 and S15 (gene set enrichment analysis results) are provided in supplementary_material_GSEA.xlsx, and Supplementary Table S14 in Supplementary_Table_S14.xlsx.**
